# Pathway-specific polygenic risk and childhood abuse in relation to functioning in early psychosis: sex-stratified evidence across two cohorts

**DOI:** 10.64898/2026.12.17.26370731

**Authors:** Teya Petrova, Giorgio Pistis, Giulia Trotta, James MacCabe, Benedicto Crespo-Facorro, Lilith Abrahamyan Empson, Pascal Steullet, Raoul Jenni, Kim Q. Do, Margot Fournier, Caitlin Ridgewell, Sandra Vieira, Philippe Conus, Javier Vázquez-Bourgon, Paul Klauser, Luis Alameda

## Abstract

Psychotic disorders arise from a complex interplay between genetic liability and environmental adversity, yet the biological processes through which these factors jointly influence illness outcomes remain poorly understood. Childhood abuse predicts poorer clinical outcomes in psychosis, but inter-individual variability suggests genetic susceptibility may moderate these effects. Pathway-specific polygenic risk scores (PRSs), restricted to biologically relevant systems implicated in schizophrenia, offer a mechanistically informed framework to investigate gene-environment (G×E) interactions. Biological sex may further shape these relationships.

We investigated whether pathway-specific PRSs interact with childhood abuse to influence three types of outcomes - symptoms, cognition and functioning, in early psychosis, in two independent cohorts: TIPP, Switzerland (*n* = 207) and PAFIP, Spain (*n* = 139). PRSs were computed with PRS-CS using expression quantitative trait loci (eQTLs) mapped to five biological pathways: neuroinflammation, oxidative stress, glutamate, GABA interneurons, and myelin. Linear regression models tested pathway-specific PRS_eQTL_ × childhood abuse interactions on each outcome. Interaction estimates were pooled across cohorts via meta-analysis. The robustness was assessed using an alternative PRS construction method (PRSice-2).

The association between higher neuroinflammation PRS_eQTL_ and poorer functioning was stronger in women with a history of abuse; this association replicated across both cohorts. No interaction was observed for symptoms or cognition, and no other pathway showed this pattern consistently. These findings suggest that genetic variation within neuroinflammatory pathways may increase vulnerability to the long-term functional consequences of early-life adversity in women.

## Introduction

Psychotic disorders arise from a complex interplay between genetic and environmental factors [1]. Twin studies estimate the heritability of schizophrenia at around 80%, yet concordance between monozygotic twins is only about one third (33%), underscoring the substantial contribution of environmental factors [2]. Psychotic disorders are also characterized by considerable heterogeneity in symptom presentation, cognitive impairment, and functional outcomes. Following a psychotic episode, some patients achieve remission and recovery, while others experience relapses or persistent symptoms [3]. Symptom severity, cognitive impairment and functional outcome are only partly related: patients with comparable symptom burden can differ substantially in cognition and everyday functioning, suggesting that these domains may have distinct determinants [4], [5]. Biological sex adds another layer of this heterogeneity, with men and women differing in prevalence, age of onset, clinical presentation, and illness course [6]. Identifying the biological and environmental determinants of this variability remains a central unresolved question.

Psychotic disorders are highly polygenic conditions, with liability arising from thousands of common variants across multiple biological systems rather than a small set of causal genes [7], [8]. Genetic liability has been linked not only to psychosis risk but also to symptom expression, cognition, and functional outcomes [9], [10]. Polygenic risk scores (PRSs) quantify this liability by aggregating the effects of many common genetic variants across the genome. While conventional genome-wide PRSs have shown associations with psychosis [10], they combine genetic variation across diverse molecular processes, limiting their biological interpretability [11]. Pathway-specific PRSs address this limitation by restricting the score to biologically defined systems. Previous work has shown that pathway-specific PRSs restricted to variants with evidence of regulating gene expression (expression quantitative trait loci, eQTLs) predicts psychosis status more reliably than PRS based on genomic proximity alone [12].

Among environmental risk factors, childhood trauma (CT), including abuse and neglect, is one of the most consistently replicated, substantially increasing the likelihood of developing psychotic disorders. CT has a meta-analytic odds ratio of 2.8 [13] and an estimated population attributable fraction of approximately 41%, the largest among the risk factors examined [14]. CT exposure, has also been associated with more severe symptoms [15], poorer global functioning [16] as well as greater cognitive impairment [17] in early psychosis. Yet, considerable variability persists among trauma-exposed individuals, suggesting that the impact of CT may depend on other factors, including genetic liability [1]. Within a gene-environment interaction (G×E) framework, individuals with greater genetic liability in relevant biological systems may be more vulnerable to the long-term effects of CT. Recent work using pathway-specific PRSs in a case-control design, found that dopamine and serotonin pathway scores moderated the association between CT and psychosis risk, with greater trauma exposure diminishing the relative influence of genetic liability [18].

This G×E interplay is likely to involve multiple biologically distinct systems rather than a single shared mechanism. Converging evidence implicates neuroinflammation, oxidative stress, neurodevelopmental alterations involving GABAergic interneurons, glutamatergic signaling, and myelination as key pathophysiological processes involved in psychotic disorders [19]. Each of these systems is sensitive to environmental influence. For instance, CT has been linked to elevated inflammatory markers and altered microglial activity [20], [21], redox dysregulation [22], GABAergic interneuron impairment [23], NMDA receptor hypofunction [24] and disrupted white matter myelination [25]. Such alterations may interact with ongoing pathophysiological processes in psychosis, potentially exacerbating dysfunction in metabolically demanding neuronal populations, and contributing to poorer clinical, functional, and cognitive outcomes.

Men and women differ in patterns of trauma exposure and stress responses, including hypothalamic-pituitary-adrenal (HPA) axis activity and immune function [26], [27]. These differences are partly mediated by sex hormones, which modulate microglial activation and the inflammatory responses to stress [28]. Genetic liability within specific pathways may therefore shape vulnerability to CT differently in male and female patients, a question that pathway-specific PRS are well suited to address.

To date, no study has examined whether pathway-specific genetic risk moderates the association between CT, operationalized as childhood abuse, and clinical outcomes in early psychosis in a sex-specific manner. To address this gap, the present study investigates whether genetic liability within five biological pathways (neuroinflammation, oxidative stress, glutamate, GABA interneurons, and myelin) modulates the effects of childhood abuse on global functioning, symptom severity and global cognitive deficit, and whether these interactions vary by sex (see **Figure 1**). We hypothesised that higher genetic liability in these pathways would amplify the association between abuse and poorer functioning, greater symptom severity and greater cognitive deficit, without a priori predictions about which pathway would be strongest, and we expected that the interactions might differ between men and women, without specifying the direction. Interaction models were fitted separately, with identical specifications, in a discovery cohort of early psychosis patients (TIPP, Switzerland) and then estimated in an independent cohort for replication (PAFIP, Spain). Replication was assessed by comparing the direction and magnitude of interaction effects, which were subsequently pooled across cohorts using meta-analysis. The study was not pre-registered, and we regard all findings as exploratory.

**Figure 1.**
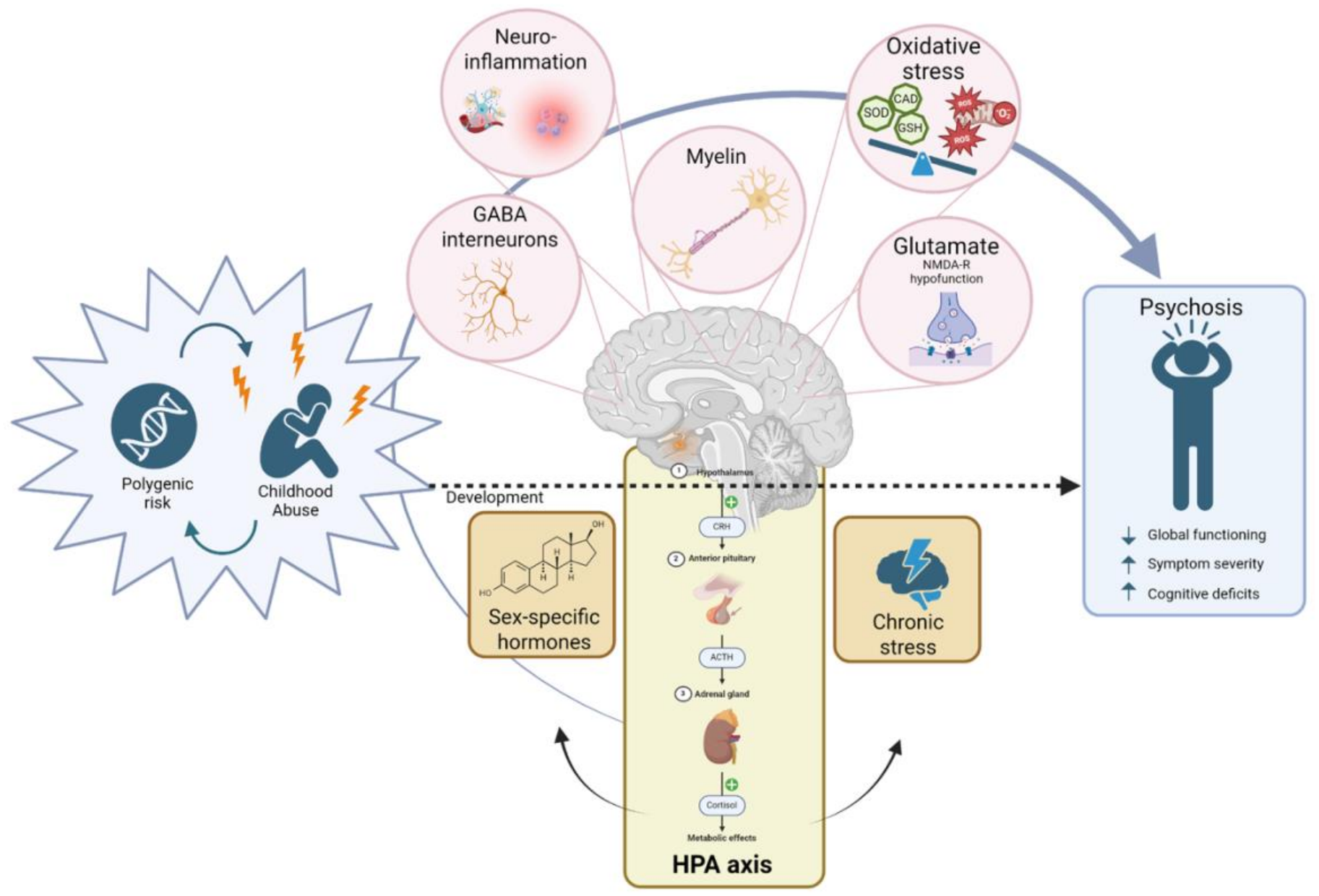
Theoretical framework of the interplay between childhood trauma, pathway-specific PRS_eQTL_ pathways, and psychosis. Adapted from Stocker et al. 2025 [29] under CC by 4.0 license, with additional pathways (GABAergic interneurons, glutamate, and myelin) integrated. Abbreviations: Adrenocorticotropic hormone (CTH); corticotropin-releasing hormone (CRH); Hypothalamus-pituitary-adrenal axis (HPA); N-methyl-D-aspartate receptor (NMDA-R).

## 2. Methods

### 2.1 Participants

The discovery analyses were performed in a sample of early psychosis patients recruited from the Treatment and Early Intervention in Psychosis Program (TIPP) in Lausanne, Switzerland. Findings were subsequently replicated in a cohort of patients treated in the Cantabria First-Episode Psychosis Program (PAFIP) in Spain.

#### 2.1.1 TIPP cohort

The sample consisted 207 early psychosis patients receiving three years of specialized program [30]. Inclusion criteria were: (1) age 18-35, (2) residing in the catchment area of Lausanne and surroundings, (3) meeting threshold criteria for psychosis as defined by the “Psychosis thereshold” subscale of the Comprehensive Assessment of At-Risk Mental States (CAARMS) [31], (4) no secondary psychosis and (5) intelligence quotient ≥70 and (6) no prior treatment with antipsychotics for ≥6 months. Diagnoses were determined by a senior psychiatrist according to the Diagnostic and Statistical Manual of Mental Disorders, Fourth Edition (DSM-IV) [32]. All subjects provided written informed consent in accordance with local institutional guidelines approved by the local Ethical Committee.

#### 2.1.2 PAFIP cohort

The replication sample comprised 139 early psychosis patients recruited from a longitudinal intervention program aimed to provide intensive and specialized treatment to individuals presenting a first episode of non-affective psychosis, carried out at the University Hospital Marqués de Valdecilla in Cantabria, Spain [33]. Inclusion criteria were: (1) age 15-60; (2) residency in the catchment area; (3) a first episode of psychosis meeting DSM-IV criteria for a diagnosis of schizophreniform disorder, schizophrenia, schizoaffective disorder, brief reactive psychosis, or psychosis not otherwise specified; and (4) no prior treatment with antipsychotic medication. Diagnoses were confirmed through the Structured Clinical Interview for DSM-IV (SCID-I) [34], conducted by a senior psychiatrist six months after baseline. Exclusion criteria included drug or alcohol dependence, intellectual disability, and a history of neurological disease or head injury. All subjects provided written informed consent prior to inclusion. The study was approved by the regional ethics committee (Clinical Research Ethics Committee of Cantabria).

### 2.2 Sociodemographic, clinical and cognitive variables

Three primary outcomes were assessed across both cohorts: global functioning, measured with the Global Assessment of Functioning scale (GAF) [35]; overall symptom severity, measured with the Brief Psychiatric Rating Scale (BPRS) [36] total score; and global cognitive deficit (GDS) [37]. The analytic sample comprised 207 TIPP and 139 PAFIP patients with available genotype and childhood abuse data. Analyses used complete cases for each outcome, so the number of patients varied per outcome (TIPP: GAF n=206, BPRS n=193, GDS n=53; PAFIP: n=139 for all outcomes). Given the reduced TIPP sample for cognition, cognitive analyses in TIPP were considered exploratory. Sociodemographic information was collected in interviews with patients and with their relatives and from medical records.

#### 2.2.1 Global functioning and symptom severity

In both cohorts, GAF and BPRS were assessed in face-to-face interviews by a trained psychologist or psychiatrist. The BPRS was used because it was the only symptom scale available in both cohorts. For both cohorts, GAF and BPRS scores reflected the worst value documented across available assessment timepoints, rather than a single baseline measurement, to capture each patient’s most severe functional and symptomatic state during early intervention care.

#### 2.2.2 Global deficit score (GDS)

Neurocognitive assessments were conducted by a trained psychologist in both cohorts. In TIPP using the MATRICS Consensus Cognitive Battery (MCCB) [38], and in PAFIP using a neuropsychological battery covering six cognitive domains known to be affected in psychosis: processing speed (WAIS-III Digit Symbol), working memory (WAIS-III Backward Digits), attention (Continuous Performance Test - Degraded Stimulus, CPT-DS), verbal memory (Rey Auditory Verbal Learning Test, RAVLT), executive function (Trail Making Test, Part B, TMT-B), and visual memory (Rey Complex Figure Test, delayed recall, RCFT). To derive a single, cross-cohort comparable index of global cognitive impairment, we computed the GDS as follows: six cognitive domains were harmonized between the MCCB (TIPP) and the neuropsychological battery (PAFIP) based on the constructs assessed by each test. The correspondence between tests is described in **Supplementary Table 1**. Within each cohort, raw scores for each domain were converted to T-scores (mean=50, SD=10), oriented so that higher values reflect better performance. Each domain T-score was then converted to a deficit rating from 0 (T≥ 40; normal) to 5 (T<20; severe impairment). The GDS was calculated as the mean deficit rating across all six harmonized domains and served as the primary cognitive outcome.

### 2.3 Childhood abuse data acquisition and operationalization

Although both abuse and neglect are associated with psychosis, the current study focused on abuse because neglect was not captured in PAFIP in a comparable way to TIPP. In TIPP, where neglect was recorded, its potential confounding role was examined in sensitivity analyses in *Section 3.7*.

In TIPP, exposure to traumatic life events was assessed by trained clinicians and case managers over the three-year treatment programme. Each patient was followed by the same case manager, who recorded exposure to different life events in a structured table. The assessment was not based on a single interview; the information was gathered progressively within a trusting relationship built through frequent contact and was supplemented by information from family members if the patient agreed. For each event type, exposure was rated as present or absent, together with the age at first exposure and its timing relative to illness onset. Patients were classified as exposed to abuse if they reported physical, sexual or emotional abuse until age 16. This framework has been described previously [39].

In PAFIP, trauma was assessed using the Childhood Traumatic Events Scale (CTES) [40], which evaluated traumatic experiences experienced before age 17 and the Recent Traumatic Events Scale which covers the past 3 years. To ensure comparability with TIPP, only events occurring before age 16 were included. Trauma severity was rated on a seven-point scale (where 1 = not at all traumatic; 4 = somewhat traumatic; and 7 = extremely traumatic). To operationalize the degree of severity, a cut-off of >4 was set for the three abuse subtypes used in this study. This framework is described in other works [41], [42].

In both cohorts, sexual, physical, emotional abuse were coded as binary indicators (present/absent). A composite abuse variable (any of the three subtypes present), served as the primary exposure measure; individual subtypes were examined separately in secondary analyses (Section 3.7).

### 2.4 Genetic data and polygenic risk score

#### 2.4.1 Genetic data

Genotyping was performed on blood-derived DNA using the Infinium OmniExpress-24 v1.3 array (TIPP) and the Illumina Infinium PsychArray (PAFIP), and genotypes were called in GenomeStudio [43]. Samples and variants were filtered on call rate (<95% in TIPP, <98% in PAFIP), minor allele frequency (MAF < 1%) and Hardy-Weinberg equilibrium. Duplicate individuals and first- and second-degree relatives were identified from pairwise kinship estimates (KING in TIPP [44]; identity-by-descent in PLINK in PAFIP [45]. To account for population stratification, principal component analysis (PCA) was performed in PLINK [45] and individuals who did not cluster with European reference samples were excluded; the first five PC were used as covariates in all analyses. Genotypes were imputed with the Haplotype Reference Consortium panel (HRC r1.1; [46]) on the Michigan Imputation Server [47]. Further details are provided in the **Supplementary Methods**.

#### 2.4.2 Pathway selection and variant identification

We focused on five pathophysiological pathways of interest [19]: (1) neuroinflammation, (2) oxidative stress, (3) glutamate, (4) GABA interneurons, and (5) myelin. Pathway genes were retrieved from the GSEA platform [48] using predefined keywords: glutamate NMDA (glutamate pathway); antioxidant, redox, oxidative stress, ROS, mitochondria (oxidative stress pathway); GABA, interneuron, extracellular matrix (interneurons pathway); astrocyte, microglia (neuroinflammation pathway); and myelin, oligodendrocytes (myelin pathway). Gene sets and pathway gene lists (glutamate: 627 genes; oxidative stress: 1355 genes; interneurons: 1347 genes; neuroinflammation: 1657 genes; myelin: 195 genes) were obtained from Pistis et al., 2022 [12].

Pathway-specific variants were identified using expression quantitative trait loci (eQTLs) from the Genotype-Tissue Expression v10 (GTEx) database (dbGaP accession phs000424.v10.p2) [49], restricted to cis-eQTLs in adult brain cortex tissue. The eQTL database was filtered to retain only variants showing a nominally significant association (*p*<0.05) with at least one gene mapped to the selected pathways. Gene set construction and eQTL filtering procedures followed the methodology described by Pistis et al. [12]. eQTL-derived pathway PRS were used in preference to SNP-mapped pathway PRS based on prior validation work in the TIPP and PAFIP cohorts, in which eQTL-derived pathway PRS, but not SNP mapped pathway PRS, showed a replicated association with early psychosis case-control status [12]. Given potential overlap between pathway gene sets, inter-pathway PRS correlations were examined for descriptive purposes in both cohorts.

#### 2.4.3 Polygenic risk score calculation

A PRS summarizes an individual’s genetic liability as the sum of their risk alleles, each weighted by its effect size from a genome-wide association study (GWAS). Here, pathway-specific PRSs were obtained by restricting this sum to eQTLs of the genes in each pathway (PRS_eQTL_).

Pathway-specific PRS_eQTL_ were calculated using the continuous shrinkage method implemented in PRS-CS [50]. Schizophrenia GWAS summary statistics were obtained from Trubetskoy et al. (2022) [8]. PRS-CS uses a high-dimensional Bayesian regression framework to infer posterior SNP effect sizes from GWAS summary statistics while accounting for linkage disequilibrium (LD) using the 1000 Genomes European LD reference panel (ldblk_1kg_eur). Genome-wide posterior SNP effect estimates were first obtained with PRS-CS and subsequently restricted to SNPs identified as eQTLs for genes belonging to each predefined biological pathway. eQTL annotations were obtained from GTEx v10 [49]. Pathway-specific scores were calculated using eQTLs showing nominal evidence of association in GTEx (*p*<0.05). PRS-CS was selected as the primary method because it models LD jointly and applies continuous shrinkage to SNP effect estimates without requiring an arbitrary GWAS *p*-value inclusion threshold. To assess the robustness of the primary findings to the PRS construction method, analyses were repeated using pathway-specific PRS_eQTL_ calculated with the standard weighted-allele approach implemented in PRSice-2 [51]. SNPs were clumped using an LD threshold of r2 = 0.01 within a 1,000-kb window, with a minor allele frequency threshold of MAF ≥ 0.01. A GWAS *p*-value threshold of P< 1 was applied, thereby retaining all eligible pathway eQTLs after clumping. As for the PRS-CS analyses, PRSice-2 scores were generated for nominally significant GTEx eQTLs.

### 2.5 Statistical analysis

#### 2.5.1 Model specifications

Linear regression analyses were conducted using the *lm* function in R (version: 2026.04.0; run in RStudio). Each pathway-specific PRS_eQTL_ was tested in a separate model, representing distinct biological hypotheses, as they were moderately to strongly correlated (*r*=0.36-0.65, all *p*>.18; **Supplementary Figures 1-4**). Each model tested the interaction between childhood abuse (binary: present/absent) and the pathway-specific PRS_eQTL_ (continuous, z-scored within cohort) on one of three continuous outcomes, global functioning (GAF), symptom severity (BPRS) or global deficit score (GDS), each analyzed in a separate model:

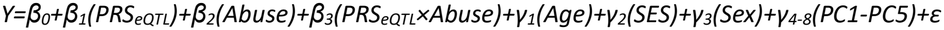

where *Y* is the outcome; *β_0_* is the intercept; *β_1_* is the association between PRS and outcome in patients without abuse, *β_2_* is the association between abuse and the outcome at the average PRS, *β_3_* is the PRS_eQTL_ *×* Abuse interaction, the primary parameter of interest, representing the difference in the PRS_eQTL_-outcome slopes between patients with and without abuse; *γ_1-8_* are the covariates (age, socio-economic status, sex and the first five ancestry-informative principal components, PC1-PC5); *ε* is the residual error. Sex was included as a covariate only in the full-sample models. Sex-stratified models (male-only, female-only) were additionally conducted. Three-way interaction models (PRS × abuse × sex) were additionally fitted in each cohort to formally test differences in the interaction across all pathways and outcomes. To examine confounding by neglect (available in TIPP only), we cross-tabulated abuse and neglect (phi coefficient (*φ)*, Fisher’s exact test) and refitted GAF interaction models adjusting for neglect, testing neglect alone, and using a combined abuse and/or neglect exposure.

#### 2.5.2 Main effects and gene-environment correlation (rGE)

Prior to interaction testing, the main effects of pathway-specific PRS_eQTL_ and childhood abuse were examined independently of each outcome. To account for potential gene-environment correlation (rGE), we tested whether PRS significantly predicted the experience of childhood abuse using logistic regression.

#### 2.5.3 Correction for multiple testing

False Discovery Rate (FDR) correction [52] was applied independently within each combination of outcome, cohort and stratification group (full sample, female-only, male-only) to account for multiple testing.

#### 2.5.4 Fixed-effects meta-analysis

To synthesize evidence across the TIPP and PAFIP cohorts, interaction coefficients (*β_3_*) were pooled for each pathway using inverse-variance-weighted fixed-effects meta-analysis, conducted separately for full samples and sex-stratified estimated. A fixed-effects model was chosen given the small number of cohorts (*k*=2).

## 3. Results

### 3.1 Sample characteristics

The clinical and demographic profiles of the discovery (TIPP) and replication (PAFIP) cohorts are detailed in **Table 1**. The final sample comprised 207 TIPP and 139 PAFIP patients (total N=346). TIPP patients were younger (24.5±5.0 vs. 30.8±9.8 years, *p*<.001) and had less severe symptomatology (BPRS: 45.3±10.5 vs. 65.1±15.7, *p*<.001) and cognitive deficits (GDS: 0.60±0.55 vs. 1.10±0.72, *p*<.001) than PAFIP patients. Global functioning did not differ significantly between cohorts (GAF: 44.9±16.6 vs. 50.7±29.0, *p*=.578). Childhood abuse was more prevalent in PAFIP than TIPP (47.5% vs. 30.6%, *p*=.002), driven primarily by higher rates of physical (33.8% vs. 21.3%) and emotional (18.8% vs. 7.9%) abuse; sexual abuse prevalence did not differ between cohorts (12.1% vs. 12.4%, *p*=.943). Sex-stratified demographics by cohorts can be found in **Supplementary Tables 2** and **3**.

**Table 1.**
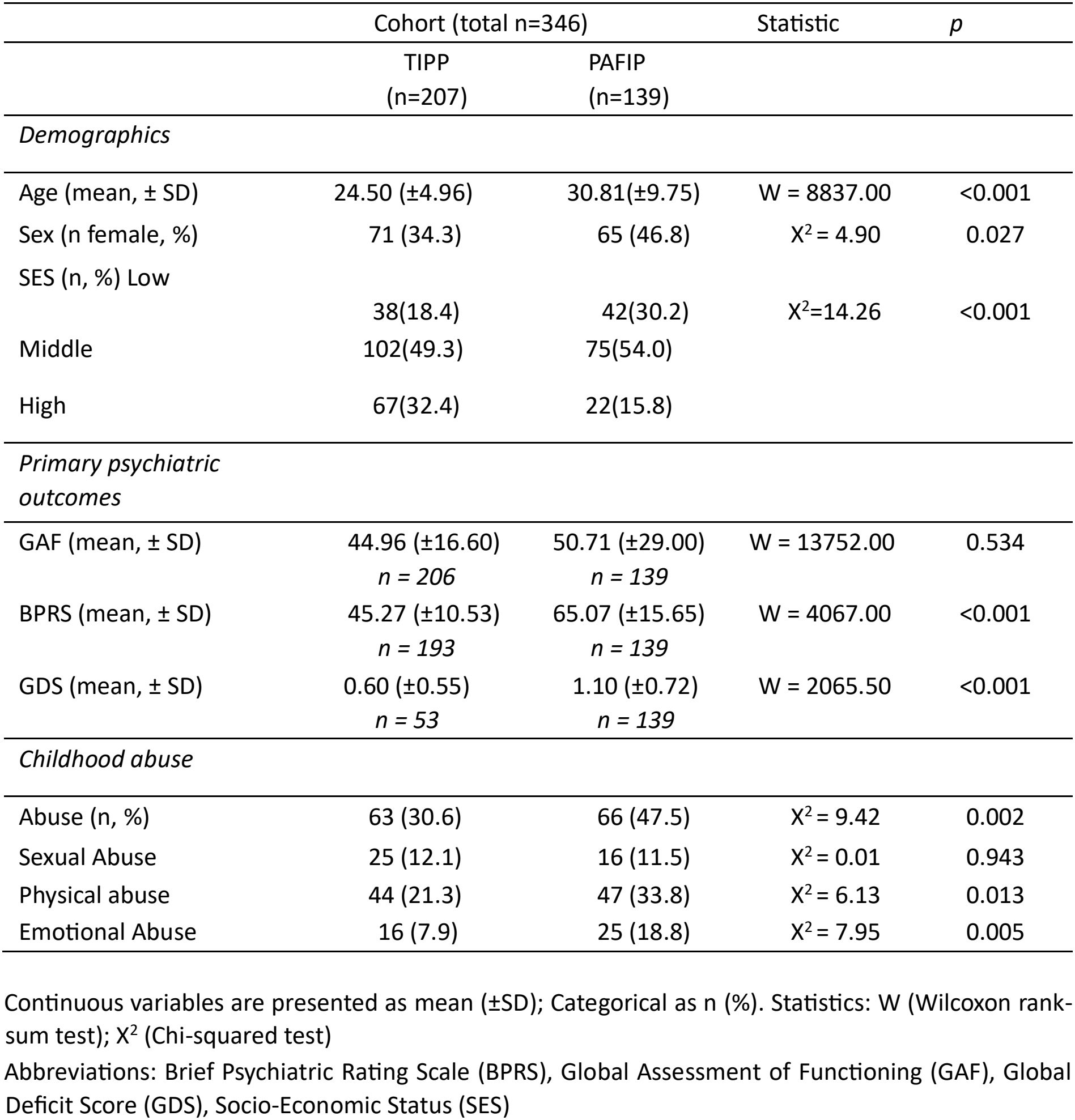
Demographics by cohort.

### 3.2 Assessment of gene-environment correlation (rGE)

No pathway PRS_eQTL_ showed evidence of gene-environment correlation (rGE) with childhood abuse in either cohort after FDR correction (all *p*_FDR_ >.151; **Supplementary Table 4** and **Supplementary Figure 5**). Glutamate showed the strongest nominal association in the PAFIP full sample (OR=1.59, 95% CI [1.06, 2.50], *p*=.030), which did not survive correction (*p*_FDR_=.151).

### 3.3 Main effects of pathway PRS_eQTL_ and childhood abuse

Before testing interactions, we examined whether childhood abuse and each pathway PRS_eQTL_ were associated with symptom severity, global functioning or cognition on their own (see **Supplementary Table 5**).

Childhood abuse showed a significant main effect on symptom severity (BPRS) in the TIPP full sample (*β*=0.26, *p*_FDR_=<.001) and in male patients specifically (*β*=0.31, *p*_FDR_=<.001), but not in TIPP female patients (*β*=0.23, *p*_FDR_=.104) and in PAFIP full sample and by sex (all *p*_FDR_>.05). No significant main effect of abuse was observed for GAF or GDS in either cohort (all *p*_FDR_>.12). Among the five pathway-specific PRS_eQTL_, only two isolated main effects reached significance: myelin was positively associated with BPRS in TIPP females (*β*=0.40, *p*_FDR_=.020), and oxidative stress was negatively associated with GAF in PAFIP females (*β*=−0.38, *p*_FDR_=.022). No other pathway-PRS_eQTL_ main effect survived correction (all *p*_FDR_>.147).

### 3.4 Pathway-specific genetic vulnerability × abuse interactions

#### 3.4.1 Global functioning (GAF)

As shown in **Figure 2A**, in the TIPP full sample, significant interaction with childhood abuse on GAF were observed for three PRS_eQTL_ pathways: neuroinflammation (*β*=−0.44, *p*_FDR_=.019), glutamate (*β*=−0.44, *p*_FDR_=.019), interneurons (*β*=−0.41, *p*_FDR_=.019). In PAFIP, the interactions for interneurons (*β*= −0.44, *p*=.015) and neuroinflammation (*β*=−0.40, *p*=.029) were similar in direction and magnitude but did not survive FDR correction (*p*_FDR_=0.071).

**Figure 2.**
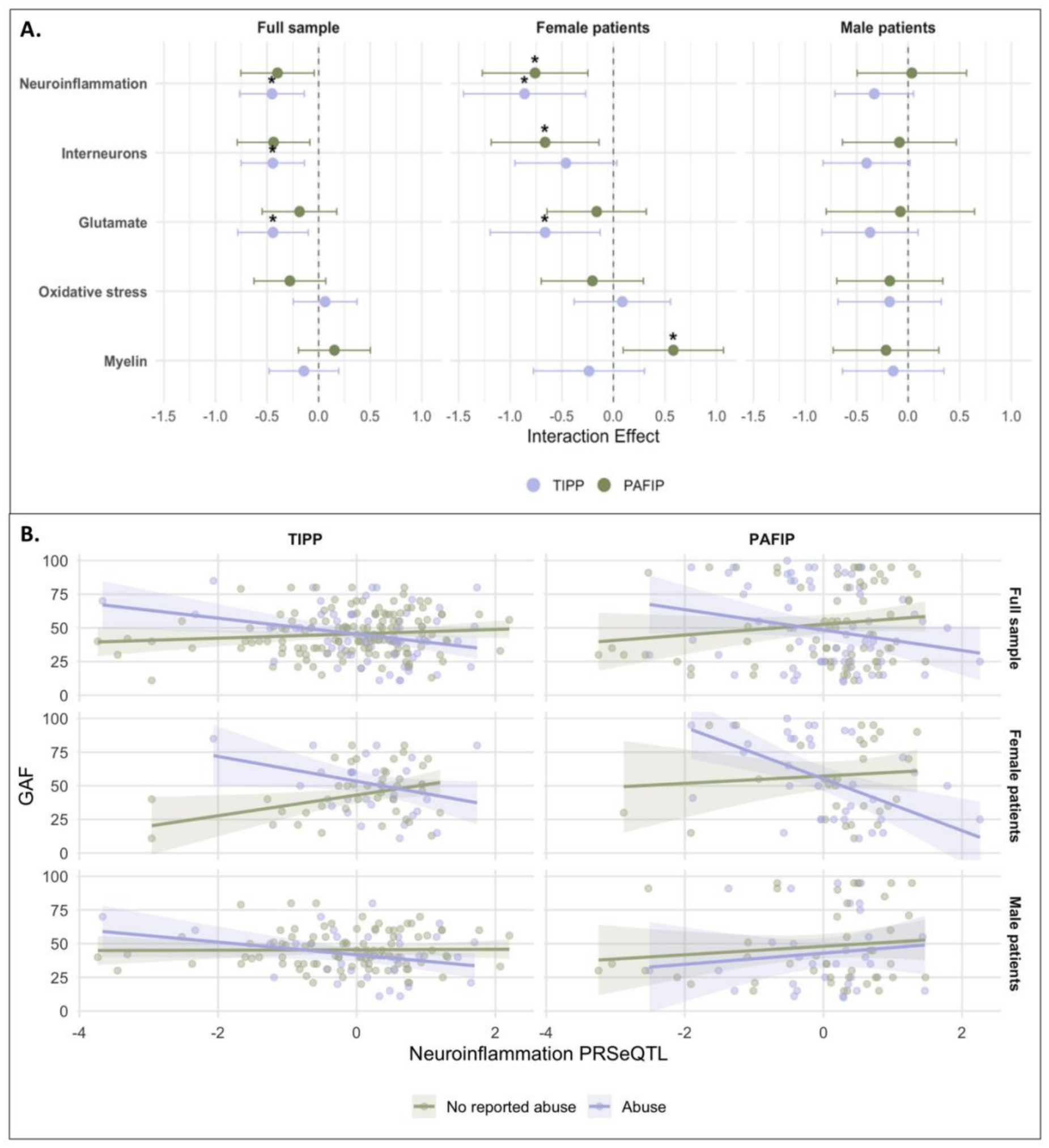
**G × E interaction on global functioning (GAF), by pathway. A**. Bars represent standardized interaction coefficients for the PRS_eQTL_ × childhood abuse interaction term, from linear regression models with age, SES, and PC1–PC5 as covariates; biological sex was additionally included as a covariate in full sample models. Error bars indicate 95 % confidence intervals. “*” indicate FDR-corrected significance (*p*_FDR_<.05). **B**. Association between neuroinflammation PRS_eQTL_ and GAF in patients with reported childhood abuse and without, in the full sample, female patients and male patients of TIPP and PAFIP. Points show individual patients. Lines and shaded bands show the model-predicted association and its 95% confidence interval from the PRS_eQTL_ × abuse interaction model, with age, SES and PC1–PC5 held at their means (and sex, in the full sample).

In sex-stratified analyses, neuroinflammation was the only pathway showing a significant interaction in female patients in both cohorts (TIPP: *β*=−0.86, *p*_FDR_=.025; PAFIP: *β*=−0.76, *p*_FDR_=.022). The interneuron interaction was significant in PAFIP females (*β*=−0.66, *p*_FDR_=.034), while glutamate interaction was significant in TIPP females only (*β*=−0.66, *p*_FDR_=.039). Myelin showed a significant interaction in PAFIP female patients (*β*=0.58, *p*_FDR_=.034), but in the opposite direction to the other significant effects and to the non-significant estimate in TIPP females (*β*=−0.24); this finding was therefore considered as an isolated effect. Full interaction results are presented in **Supplementary Table 6**.

To interpret the interaction, we estimated PRS_eQTL_-GAF associations separately in abused and non-abused patients (**Figure 2B**). In abused patients, higher neuroinflammation PRS_eQTL_ tended to be associated with lower GAF in abused patients (TIPP full sample *β*=−0.35, *p*_FDR_=.027; PAFIP females *β*=−0.66, *p*_FDR_=.004), with estimated in the same direction but not significant in the PAFIP full sample and TIPP females. In non-abused patients, associations were null or positive (all *p*_FDR_≥.126). This pattern was not observed in male patients. Consistently, abuse was associated with lower GAF at high PRS_eQTL_ (+1SD) in the TIPP full sample (−7.3 points, *p*=.040), the PAFIP full sample (−15.8 points, *p*=.034) and PAFIP females (−24.1 points, *p*=.019). Overall, the interaction indicated a more negative association between neuroinflammation PRS_eQTL_ and functioning among abused patients. Full results are presented in **Supplementary Table 7**.

Finally, formal tests of the PRS × abuse × sex interaction were not significant for any pathway, outcome or cohort (all *p*_FDR_≥.299). Although neuroinflammation estimates for GAF suggested a stronger interaction in females, these differences were not statistically significant (TIPP: *β*=−0.56, *p* =.130; PAFIP: *β*=−0.58, *p*=.116; **Supplementary Table 8**).

#### 3.4.2 Symptom Severity (BPRS total score)

In contrast to the pattern observed for global functioning, no pathway showed a significant interaction with childhood abuse on symptom severity in either cohort. The strongest nominal effect was for oxidative stress in TIPP male patients (*β*=0.41, *p*=.092). See full interaction results in **Supplementary Table 7**.

#### 3.4.2 Global cognitive deficit (GDS)

No pathway reached significance after correction (all *p*_FDR_>.127). In the full samples, the smallest *p* value was for myelin in PAFIP, (*β*=0.30, *p*=.076, *p*_FDR_=.381). No other pathway approached significance in either cohort. See full interaction results in **Supplementary Table 7**.

### 3.5 Cross-cohort meta-analysis

Inverse-variance-weighted meta-analysis of the full-sample G × E of TIPP and PAFIP estimates showed significant pooled interactions on GAF for three pathways: interneurons (*β*_pooled_ =−0.44, *p*_FDR_ <.001), neuroinflammation (*β*_pooled_=−0.43, *p*_FDR_ =<.001) and glutamate (*β*_pooled_=−0.32, *p*_FDR_=.018) (see **Figure 3**). In the sex-stratified meta-analysis, neuroinflammation pathway-PRS_eQTL_ showed by far the strongest and most significant pooled effect in female patients (*β*_pooled_ =−0.80, *p*_FDR_<.001), exceeding interneurons (*β*_pooled_ =−0.56, *p*_FDR_=.005) and glutamate (*β*_pooled_ =−0.39, *p*_FDR_=.050). No pathway reached significance in the pooled male-only meta-analysis (all *p*_FDR_>.30). See **Supplementary Table 9** for full meta-analytic results.

**Figure 3.**
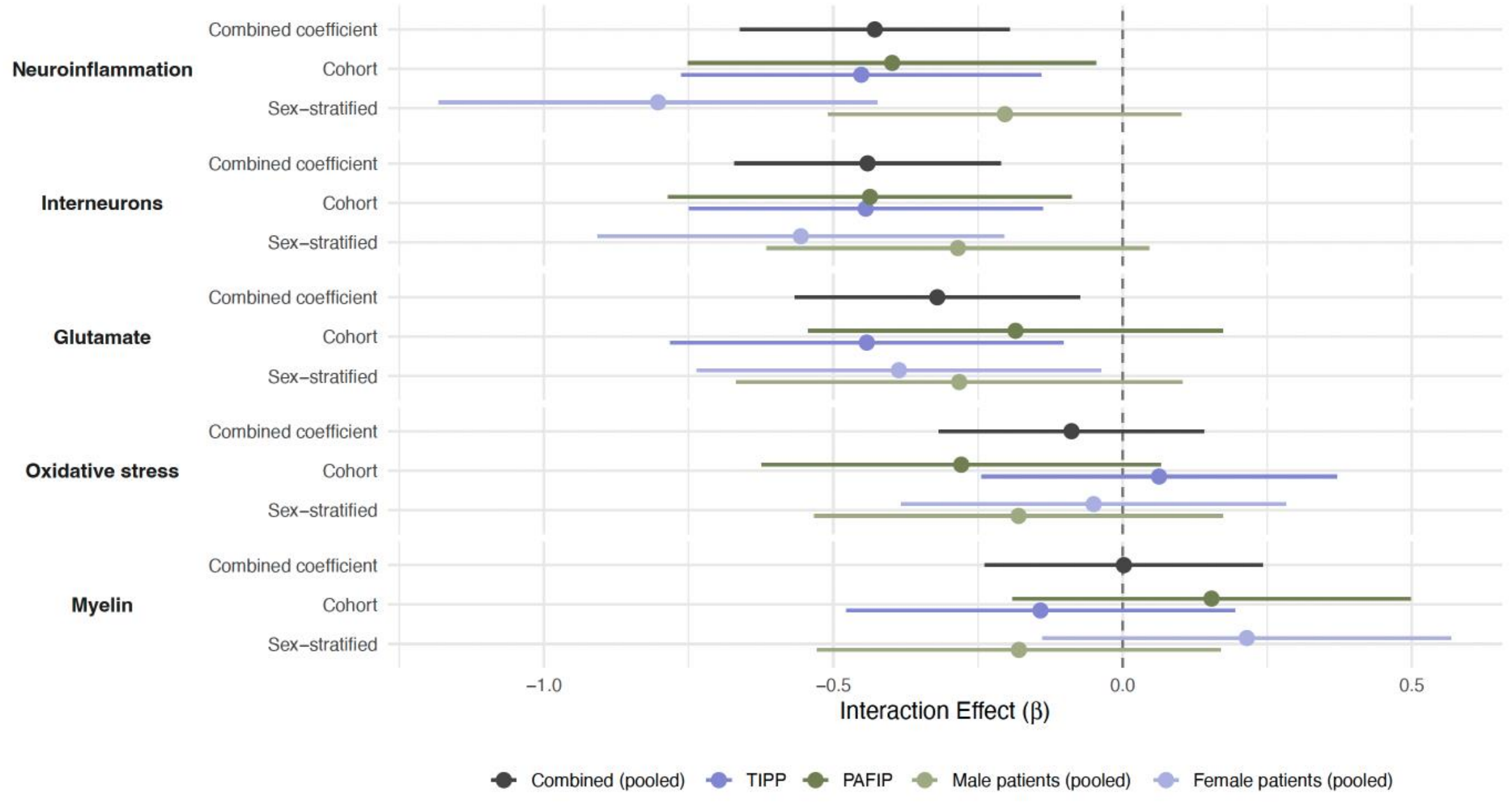
Pooled G × E interaction effects on global functioning (GAF), by pathway. For each pathway, three sets of estimates are shown, from top to bottom: the combined coefficient (the overall pooled estimate across both cohorts and both sexes); cohort-level coefficient (pooled effects computed separately for TIPP and PAFIP, full samples); and sex-stratified coefficient (effects pooled across both cohorts, separately for male and female patients). All pooled estimates were derived using inverse-variance-weighted fixed-effects meta-analysis. Error bars represent 95% confidence intervals.

### 3.6 Sensitivity analysis with PRSice-2

To assess whether findings depended on PRS construction, we repeated the primary analyses using PRSice-2 scores, which, unlike PRS-CS, uses LD clumping rather than continuous shrinkage. For GAF, neuroinflammation remained the strongest signal: it was the only pathway to survive FDR correction (TIPP Female: *β*=−0.99, *p*_FDR_=.001) and the only pathway reaching nominal significance in PAFIP female patients specifically (*β*=−0.69, *p*=.020), though it did not survive FDR correction (*p*_FDR_=.099). No other pathway reached nominal significance in either cohort or sex-stratified subgroup using PRSice-2 (all *p*>.06). This pattern reinforces neuroinflammation as the most robust finding across PRS_eQTL_ construction methods, even though only the TIPP female estimate met the formal significance threshold after correction for multiple comparisons. See **Supplementary Table 10** and **Supplementary Figure 6** for more details.

For BPRS and GDS, no pathway survived FDR correction in either cohort or sex-stratified subgroup (all *p*_FDR_ >.13), consistent with the primary analyses. Two nominal associations were observed: glutamate with BPRS in TIPP females (*p*=.025) and myelin with GDS in the PAFIP full sample (*p*=.027). Neither survived multiple-comparison correction.

### 3.7 Abuse subtypes and the role of neglect

Exploratory analyses by abuse subtype (physical, sexual, emotional) are reported in **Supplementary Tables 11**. In TIPP, interactions were strongest for sexual abuse in female patients (neuroinflammation *β*=−1.26, *p*_FDR_=.007) and were also found for physical abuse, whereas emotional abuse showed none; no subtype reproduced these effects in PAFIP (all *p*_FDR_≥.332). Abuse and neglect were moderately associated in TIPP (phi = 0.29), and the PRS × abuse interaction was not attenuated after adjustment for neglect (neuroinflammation *β*=−0.62 vs −0.45 unadjusted in the full sample; −0.88 vs −0.85 in females), whereas a combined abuse and/or neglect exposure gave weaker, non-significant interactions (full sample *β*=−0.28, *p*_FDR_ =.169; **Supplementary Table 12**).

## 4. Discussion

This study investigated whether pathway-specific genetic risk in relevant biological processes modulate the impact of childhood abuse on symptom severity, global cognitive deficit, and general functioning in two independent cohorts of early psychosis patients, and whether this association differs by sex. In the full samples, glutamate, interneurons, and neuroinflammation PRS_eQTL_ showed significant interactions with abuse on global functioning in TIPP; in full PAFIP sample, interneurons and neuroinflammation showed interactions of similar magnitude and direction but did not survive correction. The clearest finding emerged in female patients: the neuroinflammation PRS_eQTL_ × abuse interaction was significant in both cohorts, and the meta-analysis confirmed it as the strongest interaction across all pathways. However, the formal test of a sex difference (PRS × abuse × sex) was not significant in either cohort, so the female-specific pattern should be regarded as hypothesis-generating. Abuse alone was not associated with functioning, but its association with functioning varied according to genetic risk, with a negative association observed at higher levels of neuroinflammation PRS_eQTL_. This result was also supported by an alternative PRS construction method (PRSice-2), which yielded a similar pattern (significant after correction in TIPP females and nominally significant in PAFIP females). No interaction effect was found for symptom severity or global cognitive deficit.

The robustness of the primary finding was assessed using a second PRS construction method that differs in its handling of LD. PRS-CS [50] estimates SNP effects genome-wide using continuous Bayesian shrinkage informed by LD structure, with pathway-specific scores subsequently derived from the relevant eQTLs. In contrast, PRSice-2 [51] first restrict variants to the eQTLs belonging to each predefined pathway and then applies LD-based clumping within this pathway-specific SNP set, retaining independent variants for score calculation. These methodological differences may contribute to the broader pattern of nominal associations observed with PRS-CS (see Section 3.4.1), as well as the higher inter-pathway correlations obtained with this method (**Supplementary Figures 1-4**). Nevertheless, both methods identified neuroinflammation as the most consistent signal, supporting the robustness of this finding.

Neither childhood abuse nor neuroinflammation genetic risk showed a significant main effect on global functioning when examined separately, whereas their interaction was significant: the association between genetic risk and functioning differed by abuse status, being negative among abused patients (especially women) in both cohorts, and not significant among non-abused patients. In other terms, the association between abuse and functioning appeared to depend on genetic risk, with abuse being associated with lower functioning at higher levels of neuroinflammation PRS_eQTL,_ but not at average levels. In TIPP women, however, the interaction partly took a crossover form, with abused women at low PRS showing better functioning than non-abused women; the direction was the same but not significant in PAFIP, and this feature should be interpreted cautiously given the small subgroups and the few abused women at the low end of the PRS range. This pattern is consistent with genetic loading on neuroinflammation-related pathways modifying the consequences of childhood abuse, rather than acting as an independent risk factor. The interaction appeared specific to abuse rather than to childhood adversity more broadly: in TIPP, where neglect was recorded, abuse and neglect were moderately associated, yet the PRS abuse interaction was not attenuated but strengthened by adjustment for neglect, and a combined abuse and neglect exposure gave a weaker interaction (see Section 3.7). The neuroinflammation result aligns with the literature linking childhood trauma to chronic, low-grade inflammatory activation, including elevated peripheral cytokines and altered microglial activity [20], [53]. One plausible mechanism is that genetic variation in neuroinflammatory-related pathways sets an individual’s baseline inflammatory reactivity, such that CT exposure and genetic risk jointly, rather than independently, determine the resulting inflammatory burden and its downstream effects on brain function.

The concentration of this effect in female patients is consistent with several biological and epidemiological explanations. Estrogen exerts documented immunomodulatory effects on microglial activation and cytokine production [28], potentially altering the consequences of the same genetic loading in a sex-dependent manner. Sex differences in HPA axis stress reactivity [26] may similarly shape differential inflammatory responses to trauma. However, it is also possible that this pattern partly reflects differences in trauma composition rather than sex-specific biological mechanisms. Sexual abuse, which was markedly more prevalent among female than male patients in both cohorts (TIPP: 21.4% vs 7.6%; PAFIP: 21.5% vs 2.7%) and showed the strongest single interaction effect observed in this study (neuroinflammation × sexual abuse in TIPP females), may carry a distinct biological or psychological burden relative to physical or emotional abuse.

The neuroinflammation genetic load × abuse interaction was specific to global functioning and was not observed for symptom severity or cognitive deficit. This specificity may partly reflect differences in measurement stability across outcomes. The GAF scale is a broad, relatively stable measure that integrates social, occupational and psychological functioning, whereas symptom severity alone can fluctuate considerably over short periods (e.g., treatment response, acute episodes), potentially obscuring the moderation effect. It may also reflect the relatively diffuse, systemic nature of inflammatory processes, which are more plausibly linked to broad functional capacity, including occupational, social, and daily functioning, rather than to specific symptom dimensions more classically associated with dopaminergic or glutamatergic dysregulation in psychosis. Cognitive deficit, like functioning, is generally considered a comparatively stable trait-level measure in psychosis [54]. The absence of a significant interaction in this study may therefore be less attributable to the absence of a true effect and instead reflect insufficient statistical power, particularly in TIPP, where cognitive testing was completed by a reduced subsample.

This study has several methodological strengths. First, the main finding was replicated in an independent cohort recruited in a different country, providing a meaningful test of whether the finding holds beyond a single population or measurement approach. Second, pathway-specific PRS were constructed using eQTLs with documented evidence of regulating gene expression, providing a more functionally relevant basis for pathway assignment than positional gene mapping alone. Third, the robustness of the primary findings was assessed using two independent PRS construction methods (PRS-CS [50] and PRSice-2 [51], with neuroinflammation emerging as the only pathway showing a consistent signal across both approaches. Fourth, cohort-specific estimates were combined in an inverse-variance-weighted meta-analysis, which gave a single, more precise estimate of the interaction and confirmed consistency in the direction of effects across cohorts.

Several limitations need consideration. First, the overall sample size was modest, limiting power for subgroup analyses; replication in an independent cohort mitigates, but does not remove, this concern. Second, the two cohorts relied on different assessment instruments (clinician-elicited history in TIPP vs. self-reported in PAFIP), and the measures may not capture fully equivalent constructs despite alignment on age cutoff and abuse type. Third, we measured genetic liability within biological pathways, not the biological processes themselves. We did not assess, for instance, inflammatory or oxidative stress markers, so we cannot show that these processes differ in our patients or that they mediate the interactions. The mechanisms discussed above are therefore inferred from the literature, particularly for neuroinflammation, the primary finding. Fourth, neglect, which frequently co-occurs with abuse, was recorded only in TIPP; adjusting for it strengthened the abuse interaction there, but the subgroups were small and the question could not be examined in PAFIP. We focused on abuse, among the adversity types most strongly associated with psychosis, but other adversities were not assessed. Fifth, the pathways were selected a priori from an existing framework [19] and do not cover all relevant biology. Finally, the analyses were restricted to individuals of European ancestry, so the findings may not generalize to other populations, where allele frequencies, LD, and the performance of polygenic scores differ.

## 5. Conclusion

Genetic risk within the neuroinflammation PRS_eQTL_ pathway interacts with childhood abuse in its association with poorer global functioning in early psychosis, with the strongest and most consistent effect in female patients, although a formal sex difference could not be established. In women, this interaction was significant in two independent cohorts and in their meta-analysis and was supported by an alternative PRS construction method. These findings support a pathway-specific, sex-informed approach to understanding how genetic and environmental risk jointly shape clinical trajectories in psychosis and highlight neuroinflammation as a candidate biological mechanism warranting further investigation.

## Data Availability

All data produced in the present study are available upon reasonable request to the authors.

## Acknowledgements

We thank all patients and their families, and the clinical teams and case managers of the TIPP and PAFIP programs, for their contribution to recruitment, assessment and data collection. We thank Morgane Baumgartner, Adeline Cottier and Gloria Reuteler for their technical support, blood sampling and DNA processing.

## Author contributions

TP conceived and designed the study, conducted the statistical analyses and drafted the manuscript. GP developed the polygenic risk scores (PRSs), supervised the work, and contributed to the statistical analyses. GT contributed to the statistical analyses and critically reviewed the manuscript. PK and LA supervised the work, contributed to the conceptualization of the study and statistical analyses, and critically revised the manuscript. JM, BCF, LAE, PS, RJ, KQD, MF, CR, SV, PH, and JV-B reviewed the manuscript and provided feedback. All authors approved the final version of the manuscript.

## Additional information

Supplementary material is available at: [insert link]

