## Supplementary material for "Pathway-specific polygenic risk and childhood abuse in relation to functioning in early psychosis: sex-stratified evidence across two cohorts"

### Table of Contents



***Supplementary Methods*** ... ***3***

- **Supplementary Table 1. Harmonization of cognitive domains between TIPP and PAFIP used to compute the Global Deficit Score (GDS)** ... **3**
- **Genetic data** ... **3**

***Inter-pathway correlations*** ... ***4***

- **Supplementary Figure 1. Correlation heatmap of $PRS_{eQTL}$ in TIPP (PRS-CS)** ... **4**
- **Supplementary Figure 2. Correlation heatmap of $PRS_{eQTL}$ in PAFIP (PRS-CS)** ... **4**
- **Supplementary Figure 3. Correlation heatmap of $PRS_{eQTL}$ in TIPP (PRSice-2)** ... **5**
- **Supplementary Figure 4. Correlation heatmap of $PRS_{eQTL}$ in PAFIP (PRSice-2)** ... **5**

***Sex-stratified demographic characteristics*** ... ***6***

- **Supplementary Table 2. Sex-stratified TIPP sample characteristics** ... **6**
- **Supplementary Table 3. Sex-stratified PAFIP sample characteristics** ... **6**

***Gene-environment correlation (rGE)*** ... ***7***

- **Supplementary Table 4. Gene-environment correlation (rGE) results** ... **7**
- **Supplementary Figure 5. Gene-environment correlation forest plot (rGE)** ... **7**

***Main effects of childhood abuse and pathway-specific $PRS_{eQTL}$ on clinical outcomes*** ... ***8***

- **Supplementary Table 5. Main effects of childhood abuse and of each pathway PRS on global functioning (GAF), symptom severity (BPRS) and global cognitive deficit (GDS), by cohort and group.** ... **8**

***G x E interaction on clinical outcomes*** ... ***10***

- **Supplementary Table 6. PRS × childhood abuse interaction on GAF, BPRS and GDS, by cohort, group and pathway.** ... **10**
- **Supplementary Table 7. Decomposition of the neuroinflammation PRSeQTL × childhood abuse interaction on global functioning (GAF)** ... **12**

***Three-way interaction*** ... ***13***

- **Supplementary Table 8.** ... **13**

***Meta-analysis results*** ... ***14***

- **Supplementary Table 9. Inverse-variance-weighted meta-analysis of pooled G × E coeffcients of TIPP and PAFIP on GAF** ... **14**

***G × E results with PRSice-2*** ... ***15***

- **Supplementary Table 10. G × E on GAF results with cross-validation method PRSice-2** ... **15**
- **Supplementary Figure 6. G × E interaction on GAF with PRSice-2** ... **16**

***Exploratory analyses (abuse subtypes and the role of neglect)*** ... ***16***

- **Supplementary Table 11.** ... **16**
- **Supplementary Table 12.** ... **17**

***Supplementary references*** ... ***18***

### Supplementary Methods

**Supplementary Table 1**. **Harmonization of cognitive domains between TIPP and PAFIP used to compute the Global Deficit Score (GDS)**

| Domain | TIPP | PAFIP |
| --- | --- | --- |
| Processing speed | BACS | Digit Symbol Coding (WAIS-III) |
| Working memory | LNS | Backward Digits (WAIS-III) |
| Attention/vigilance | CPT-IP | CPT-DS |
| Verbal learning | HVLT-R | RAVLT |
| Executive function/reasoning | NAB Mazes | TMT-B |
| Visual learning | BVMT-R | RCFT Delayed Recall |

Abbreviations: BACS, Brief Assessment of Cognition in Schizophrenia; BVMT-R, Brief Visuospatial Memory Test-Revised; CPT-DS, Continuous Performance Test-Degraded Stimulus; CPT-IP, Continuous Performance Test–Identical Pairs; HVLT-R, Hopkins Verbal Learning Test–Revised; NAB, Neuropsychological Assessment Battery; RAVLT, Rey Auditory Verbal Learning Test; RCFT, Rey Complex Figure Test; TMT-B, Trail Making Test, Part B; WAIS-III, Wechsler Adult Intelligence Scale, Third Edition.

#### Genetic data

Quality control and imputation followed the pipeline described in Pistis et al. (2022). In both cohorts, duplicate individuals and first- and second-degree relatives were identified from pairwise kinship estimates and removed [1], [2]. Population stratification was assessed by principal component analysis in PLINK [2], and individuals who did not cluster with European samples were excluded. Phasing and imputation used the Haplotype Reference Consortium reference panel (r1.1; [3]) on the Michigan Imputation Server [4].

*TIPP.* Genotyping was performed in two batches, and genotypes from both were called together. Relatedness was estimated with KING. Individuals with a call rate below 95% were excluded. Variants were removed if they were monomorphic or had a minor allele frequency (MAF) below 1%, a call rate below 95%, or a Hardy-Weinberg equilibrium (HWE) $p$-value below $1 \times 10^{-6}$. Haplotypes were phased with SHAPEIT2 [5] and imputed with Minimac3 [4].

*PAFIP.* Relatedness was estimated from pairwise identity-by-descent values in PLINK. Individuals and variants with a call rate below 98% were removed, as were variants with MAF below 0.5% and individuals whose heterozygosity exceeded 3.81 standard deviations. Variants with an HWE $p$-value below $1 \times 10^{-4}$ or MAF below 1% were then excluded, followed by palindromic variants and variants whose MAF differed by more than 10% from European reference populations. Phasing used Eagle [6] and imputation Minimac4 [4]. Imputed allele dosages were used to avoid missing genotypes, and variants were retained if MAF > 1% and imputation quality (Rsq) > 0.3.

### Inter-pathway correlations

**Supplementary Figure 1.** Correlation heatmap of $PRS_{eQTL}$ in TIPP (PRS-CS)

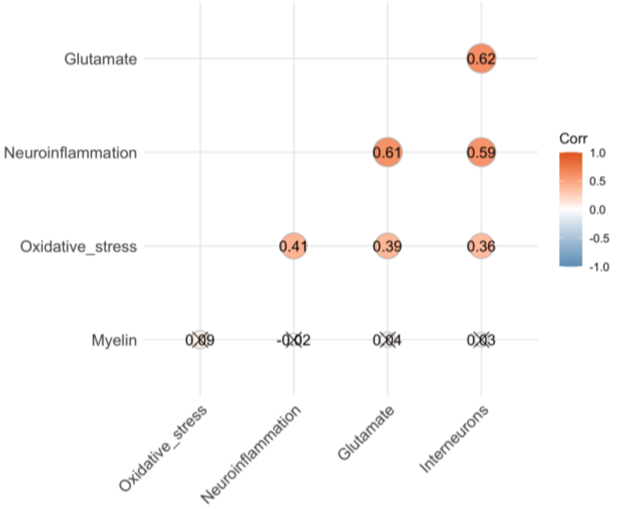


**Supplementary Figure 2.** Correlation heatmap of $PRS_{eQTL}$ in PAFIP (PRS-CS)

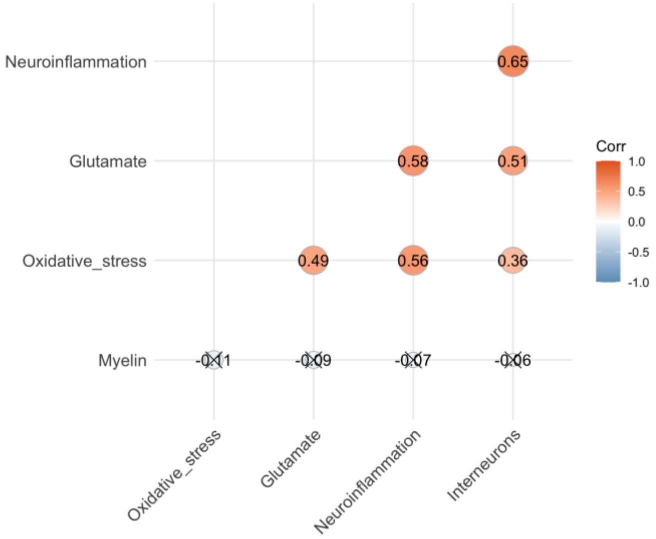

**Supplementary Figure 3.** Correlation heatmap of $PRS_{eQTL}$ in TIPP (PRSice-2)

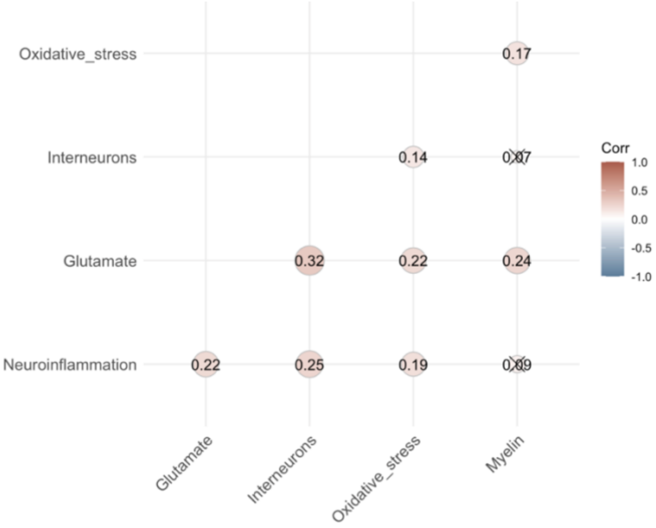



**Supplementary Figure 4.** Correlation heatmap of $PRS_{eQTL}$ in PAFIP (PRSice-2)

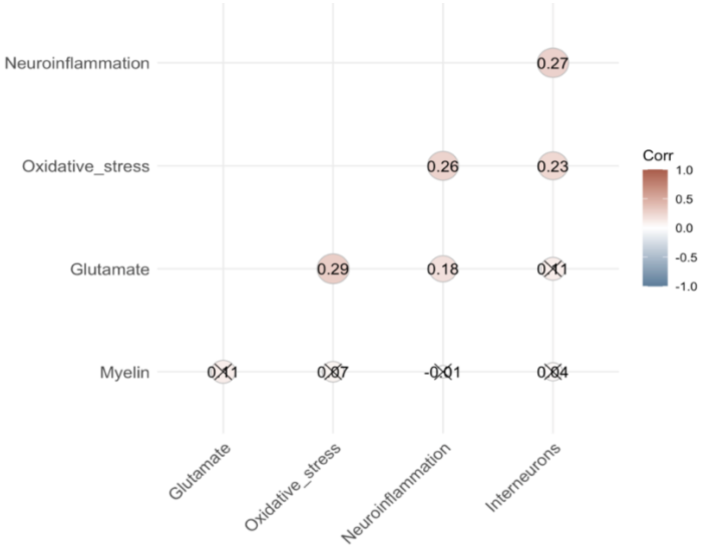

### Sex-stratified demographic characteristics

**Supplementary Table 2**. Sex-stratified TIPP sample characteristics

| Variable | Male (n = 136) | Female (n = 71) | Test statistic | *p* |
|---|---|---|---|---|
| Age (years, SD) | 23.70 (4.50) | 26.03 (5.45) | W = 3604 | **.003** |
| GAF (mean, SD) | 44.25 (14.79) | 46.70 (19.64) | t = −0.92 | .358 |
| BPRS (mean, SD) | 45.47 (10.66) | 44.88 (10.38) | W = 4379 | .551 |
| GDS (mean, SD) | 0.65 (0.58) | 0.46 (0.45) | W = 319 | .274 |
| SES, low (n, %) | 25 (18.4%) | 13 (18.3%) | $\chi^2$ = 0.11 | .947 |
| SES, middle | 66 (48.5%) | 36 (50.7%) | | |
| SES, high | 45 (33.1%) | 22 (31.0%) | | |
| Any abuse (n, %) | 34 (25.2%) | 29 (40.8%) | $\chi^2$ = 4.66 | **.031** |
| Sexual abuse | 10 (7.6%) | 15 (21.4%) | $\chi^2$ = 6.87 | **.009** |
| Physical abuse | 25 (18.8%) | 19 (27.1%) | $\chi^2$ = 1.42 | .233 |
| Emotional abuse | 11 (8.8%) | 5 (7.1%) | $\chi^2$ = 0.02 | .895 |

Note: Continuous variables are presented as mean (±SD); Categorical as n (%). Statistics: [W] Wilcoxon rank-sum test; [$\chi^2$] Chi-squared test

Abbreviations: Brief Psychotic Rating Scale (BPRS), Global Assessment of Functioning (GAF), Global Deficit Score (GDS), Socio-Economic Status (SES)

**Supplementary Table 3**. **Sex-stratified PAFIP sample characteristics**

| Variable | Male (n = 74) | Female (n = 65) | Test statistic | *p* |
|---|---|---|---|---|
| Age (years, SD) | 28.17 (7.74) | 33.82 (10.92) | W = 1684 | **.002** |
| GAF (mean, SD) | 44.77 (28.37) | 56.34 (28.90) | W = 1913.5 | **.038** |
| BPRS (mean, SD) | 66.07 (16.07) | 63.94 (15.21) | t = 0.80 | .424 |
| GDS (mean, SD) | 1.13 (0.81) | 1.07 (0.61) | W = 2413 | .975 |
| SES, low (n, %) | 22 (29.7%) | 20 (30.8%) | $\chi^2$ = 0.36 | .835 |
| SES, middle | 39 (52.7%) | 36 (55.4%) | | |
| SES, high | 13 (17.6%) | 9 (13.8%) | | |
| Any abuse (n, %) | 30 (40.5%) | 36 (55.4%) | $\chi^2$ = 2.49 | .114 |
| Sexual abuse | 2 (2.7%) | 14 (21.5%) | $\chi^2$ = 10.27 | **.001** |
| Physical abuse | 21 (28.4%) | 26 (40.0%) | $\chi^2$ = 1.60 | .206 |
| Emotional abuse | 12 (16.4%) | 13 (21.7%) | $\chi^2$ = 0.30 | .586 |

Note: Continuous variables are presented as mean (±SD); Categorical as n (%). Statistics: [W] Wilcoxon rank-sum test; [$X^2$] Chi-squared test

Abbreviations: Brief Psychotic Rating Scale (BPRS), Global Assessment of Functioning (GAF), Global Deficit Score (GDS), Socio-Economic Status (SES)

### Gene-environment correlation (rGE)

**Supplementary Table 4**. Gene-environment correlation (rGE) results

| Cohort | Pathway | OR | 95% CI | $p$ | $p_{FDR}$ |
| --- | --- | --- | --- | --- | --- |
| TIPP | Neuroinflammation | 1.08 | [0.78, 1.52] | .645 | .807 |
| | Interneurons | 1.22 | [0.88, 1.72] | .238 | .807 |
| | Glutamate | 1.03 | [0.75, 1.44] | .880 | .880 |
| | Oxidative stress | 1.11 | [0.80, 1.55] | .532 | .807 |
| | Myelin | 1.10 | [0.78, 1.55] | .599 | .807 |
| PAFIP | Neuroinflammation | 0.89 | [0.61, 1.30] | .539 | .557 |
| | Interneurons | 0.87 | [0.59, 1.27] | .474 | .557 |
| | Glutamate | 1.59 | [1.06, 2.50] | .030 | .151 |
| | Oxidative stress | 1.12 | [0.76, 1.66] | .557 | .557 |
| | Myelin | 0.79 | [0.53, 1.15] | .225 | .557 |

Note: Odds ratio of childhood abuse per 1-SD increase in the pathway PRS (logistic regression adjusted for age, SES, sex and PC1–PC5)

**Supplementary Figure 5**. Gene-environment correlation forest plot (rGE)

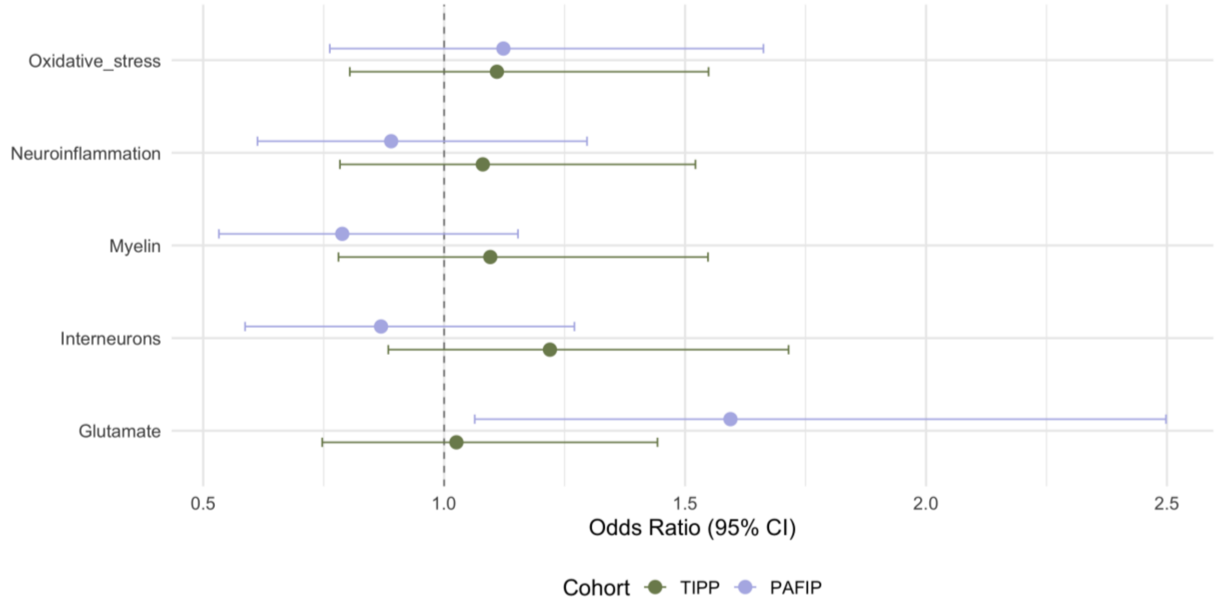


Note: Odds ratio of childhood abuse per 1-SD increase in the pathway PRS (logistic regression adjusted for age, SES, sex and PC1–PC5)

### Main effects of childhood abuse and pathway-specific $PRS_{eQTL}$ on clinical outcomes

**Supplementary Table 5**. Main effects of childhood abuse and of each pathway PRS on global functioning (GAF), symptom severity (BPRS) and global cognitive deficit (GDS), by cohort and group.

| | | | TIPP | | | PAFIP | | |
|---|---|---|---|---|---|---|---|---|
| **Outcome** | **Group** | **Predictor** | **β (SE)** | $p$ | $p_{FDR}$ | **β (SE)** | $p$ | $p_{FDR}$ |
| GAF | Full sample | Abuse (any) | −0.03 (0.08) | .673 | – | −0.08 (0.09) | .418 | – |
| | | Neuroinflammation | −0.03 (0.07) | .683 | .854 | 0.00 (0.09) | .973 | .973 |
| | | Interneurons | −0.03 (0.07) | .671 | .854 | 0.01 (0.09) | .955 | .973 |
| | | Glutamate | 0.05 (0.07) | .524 | .854 | 0.06 (0.09) | .477 | .973 |
| | | Oxidative stress | −0.07 (0.07) | .312 | .854 | −0.09 (0.09) | .317 | .973 |
| | | Myelin | 0.00 (0.08) | .964 | .964 | −0.02 (0.09) | .792 | .973 |
| | Female | Abuse (any) | 0.17 (0.13) | .205 | – | −0.02 (0.14) | .897 | – |
| | | Neuroinflammation | 0.09 (0.13) | .486 | .873 | −0.25 (0.13) | .059 | .147 |
| | | Interneurons | −0.02 (0.12) | .873 | .873 | −0.17 (0.13) | .172 | .287 |
| | | Glutamate | 0.07 (0.12) | .600 | .873 | −0.06 (0.13) | .635 | .635 |
| | | Oxidative stress | 0.02 (0.13) | .862 | .873 | −0.38 (0.13) | .004 | **.022** |
| | | Myelin | 0.04 (0.13) | .790 | .873 | 0.11 (0.13) | .418 | .523 |
| | Male | Abuse (any) | −0.12 (0.09) | .185 | – | −0.09 (0.13) | .506 | – |
| | | Neuroinflammation | −0.09 (0.09) | .342 | .856 | 0.13 (0.12) | .300 | .330 |
| | | Interneurons | −0.02 (0.09) | .810 | .976 | 0.17 (0.13) | .186 | .310 |
| | | Glutamate | 0.03 (0.09) | .707 | .976 | 0.22 (0.12) | .079 | .310 |
| | | Oxidative stress | −0.17 (0.09) | .071 | .356 | 0.12 (0.13) | .330 | .330 |
| | | Myelin | 0.00 (0.09) | .976 | .976 | −0.18 (0.13) | .164 | .310 |
| BPRS | Full sample | Abuse (any) | 0.26 (0.07) | **.001** | – | 0.18 (0.09) | .059 | – |
| | | Neuroinflammation | −0.06 (0.07) | .419 | .698 | −0.04 (0.09) | .650 | .812 |
| | | Interneurons | 0.03 (0.07) | .737 | .922 | −0.02 (0.09) | .819 | .819 |
| | | Glutamate | −0.11 (0.08) | .163 | .677 | −0.10 (0.09) | .278 | .785 |
| | | Oxidative stress | 0.00 (0.07) | .983 | .983 | −0.07 (0.09) | .471 | .785 |
| | | Myelin | 0.08 (0.08) | .271 | .677 | −0.08 (0.09) | .363 | .785 |
| | Female | Abuse (any) | 0.23 (0.14) | .104 | – | 0.09 (0.14) | .510 | – |
| | | Neuroinflammation | −0.02 (0.15) | .884 | .923 | 0.00 (0.14) | .994 | .994 |
| | | Interneurons | 0.02 (0.14) | .872 | .923 | 0.06 (0.13) | .678 | .848 |
| | | Glutamate | −0.08 (0.14) | .573 | .923 | −0.09 (0.14) | .500 | .848 |
| | | Oxidative stress | 0.01 (0.14) | .923 | .923 | 0.09 (0.14) | .536 | .848 |
| | | Myelin | 0.40 (0.13) | .004 | **.020** | −0.15 (0.13) | .267 | .848 |
| | Male | Abuse (any) | 0.31 (0.09) | **.001** | – | 0.17 (0.13) | .186 | – |
| | | Neuroinflammation | −0.07 (0.09) | .420 | .902 | −0.07 (0.12) | .558 | .681 |
| | | Interneurons | 0.01 (0.09) | .902 | .902 | −0.05 (0.13) | .681 | .681 |
| | | Glutamate | −0.13 (0.09) | .166 | .828 | −0.16 (0.12) | .207 | .518 |
| | | Oxidative stress | −0.02 (0.09) | .814 | .902 | −0.17 (0.12) | .173 | .518 |
| | | Myelin | −0.04 (0.09) | .655 | .902 | 0.08 (0.13) | .541 | .681 |
| GDS | Full sample | Abuse (any) | −0.23 (0.15) | .123 | – | −0.02 (0.09) | .861 | – |
| | | Neuroinflammation | 0.07 (0.11) | .534 | .884 | 0.00 (0.08) | .961 | .961 |

| | | | **TIPP** | | | **PAFIP** | | |
|---|---|---|---|---|---|---|---|---|
| **Outcome** | **Group** | **Predictor** | **β (SE)** | $\boldsymbol{p}$ | $\boldsymbol{p}_{\textbf{FDR}}$ | **β (SE)** | $\boldsymbol{p}$ | $\boldsymbol{p}_{\textbf{FDR}}$ |
| | | Interneurons | 0.03 (0.14) | .854 | .884 | −0.06 (0.08) | .496 | .827 |
| | | Glutamate | 0.17 (0.14) | .233 | .750 | −0.08 (0.09) | .325 | .812 |
| | | Oxidative stress | 0.17 (0.16) | .300 | .750 | −0.02 (0.09) | .841 | .961 |
| | | Myelin | 0.02 (0.15) | .884 | .884 | 0.10 (0.08) | .252 | .812 |
| | Female | Abuse (any) | −0.07 (0.27) | .803 | – | 0.11 (0.12) | .396 | – |
| | | Neuroinflammation | −0.30 (0.29) | .350 | .826 | −0.14 (0.12) | .262 | .590 |
| | | Interneurons | −0.11 (0.24) | .661 | .826 | −0.12 (0.12) | .298 | .590 |
| | | Glutamate | −0.01 (0.36) | .970 | .970 | −0.09 (0.12) | .482 | .590 |
| | | Oxidative stress | −0.38 (0.18) | .085 | .425 | −0.09 (0.13) | .461 | .590 |
| | | Myelin | 0.14 (0.27) | .625 | .826 | −0.06 (0.12) | .590 | .590 |
| | Male | Abuse (any) | −0.18 (0.16) | .294 | – | −0.06 (0.12) | .631 | – |
| | | Neuroinflammation | 0.06 (0.13) | .635 | .855 | 0.14 (0.11) | .215 | .441 |
| | | Interneurons | 0.01 (0.17) | .965 | .965 | 0.14 (0.12) | .264 | .441 |
| | | Glutamate | 0.09 (0.16) | .597 | .855 | 0.02 (0.12) | .869 | .869 |
| | | Oxidative stress | 0.32 (0.21) | .150 | .750 | 0.09 (0.12) | .462 | .577 |
| | | Myelin | 0.07 (0.17) | .684 | .855 | 0.23 (0.12) | .062 | .310 |

Note: β (SE), standardized coefficient and standard error from models without interaction term, one pathway per model, each including abuse and the PRS. $p$, uncorrected p value; $p_{\text{FDR}}$, Benjamini–Hochberg adjusted $p$ value across the five pathways within each outcome, cohort and group (bold, $p_{\text{FDR}} < .05$). Abuse (any – presence of either sexual, physical or emotional) is a single test per model. Full-sample models were adjusted for age, SES, sex and PC1–PC5; sex-stratified models for age, SES and PC1–PC5.

### G x E interaction on clinical outcomes

**Supplementary Table 6**. PRS × childhood abuse interaction on GAF, BPRS and GDS, by cohort, group and pathway

| Cohort | Group | Pathway | B (SE) | β [95% CI] | $\Delta R^2$ | $p$ | $p_{FDR}$ |
|---|---|---|---|---|---|---|---|
| **GAF** | | | | | | | |
| TIPP | Full sample | Glutamate | −7.5 (2.9) | −0.44 [−0.78, −0.10] | 0.028 | .011 | **.019** |
| | | Interneurons | −6.9 (2.6) | −0.41 [−0.72, −0.11] | 0.030 | .009 | **.019** |
| | | Myelin | −2.1 (2.9) | −0.14 [−0.46, 0.21] | −0.002 | .461 | .577 |
| | | Neuroinflammation | −7.4 (2.7) | −0.44 [−0.76, −0.13] | 0.034 | .006 | **.019** |
| | | Oxidative stress | 0.9 (2.7) | 0.06 [−0.25, 0.37] | −0.004 | .706 | .688 |
| | Female | Glutamate | −13.0 (5.2) | −0.66 [−1.19, −0.13] | 0.076 | .016 | **.039** |
| | | Interneurons | −9.0 (4.8) | −0.46 [−0.95, 0.03] | 0.038 | .067 | .112 |
| | | Myelin | −4.6 (5.3) | −0.24 [−0.78, 0.30] | −0.004 | .383 | .479 |
| | | Neuroinflammation | −16.9 (5.8) | −0.86 [−1.45, −0.27] | 0.105 | .005 | **.025** |
| | | Oxidative stress | 1.7 (4.6) | 0.09 [−0.38, 0.55] | −0.014 | .712 | .712 |
| | Male | Glutamate | −5.6 (3.5) | −0.37 [−0.84, 0.09] | 0.013 | .113 | .189 |
| | | Interneurons | −5.4 (3.2) | −0.40 [−0.78, 0.06] | 0.022 | .094 | .189 |
| | | Myelin | −1.7 (3.7) | −0.15 [−0.61, 0.38] | −0.006 | .642 | .642 |
| | | Neuroinflammation | −4.7 (2.9) | −0.33 [−0.69, 0.07] | 0.016 | .106 | .189 |
| | | Oxidative stress | −2.7 (3.8) | −0.18 [−0.68, 0.32] | −0.004 | .477 | .592 |
| PAFIP | Full sample | Glutamate | −5.4 (5.3) | −0.18 [−0.55, 0.18] | 0.000 | .313 | .384 |
| | | Interneurons | −12.7 (5.2) | −0.44 [−0.79, −0.09] | 0.038 | .015 | .071 |
| | | Myelin | 4.5 (5.1) | 0.15 [−0.19, 0.50] | −0.002 | .384 | .384 |
| | | Neuroinflammation | −11.6 (5.2) | −0.40 [−0.75, −0.04] | 0.030 | .029 | .071 |
| | | Oxidative stress | −8.1 (5.1) | −0.28 [−0.63, 0.07] | 0.012 | .115 | .192 |
| | Female | Glutamate | −4.7 (6.9) | −0.16 [−0.64, 0.32] | −0.010 | .502 | .502 |
| | | Interneurons | −19.1 (7.5) | −0.66 [−1.18, −0.14] | 0.088 | .014 | **.034** |
| | | Myelin | 16.8 (7.0) | 0.58 [0.09, 1.07] | 0.079 | .020 | **.034** |
| | | Neuroinflammation | −21.9 (7.4) | −0.76 [−1.27, −0.25] | 0.118 | .004 | **.022** |
| | | Oxidative stress | −5.9 (7.1) | −0.20 [−0.70, 0.29] | −0.005 | .413 | .502 |
| | Male | Glutamate | −2.2 (10.2) | −0.08 [−0.80, 0.64] | −0.015 | .832 | .896 |
| | | Interneurons | −2.4 (7.8) | −0.09 [−0.64, 0.47] | −0.014 | .758 | .896 |
| | | Myelin | −6.1 (7.3) | −0.21 [−0.73, 0.30] | −0.005 | .404 | .896 |
| | | Neuroinflammation | 1.0 (7.5) | 0.04 [−0.49, 0.56] | −0.016 | .896 | .896 |
| | | Oxidative stress | −5.1 (7.3) | −0.18 [−0.69, 0.33] | −0.008 | .489 | .896 |
| **BPRS** | | | | | | | |
| TIPP | Full sample | Glutamate | 1.6 (1.8) | 0.15 [−0.19, 0.49] | −0.001 | .393 | .689 |
| | | Interneurons | 0.0 (1.7) | 0.00 [−0.31, 0.32] | −0.005 | .984 | .984 |
| | | Myelin | 1.1 (1.8) | 0.10 [−0.23, 0.43] | −0.003 | .551 | .689 |
| | | Neuroinflammation | 1.2 (1.7) | 0.11 [−0.20, 0.43] | −0.003 | .477 | .689 |
| | | Oxidative stress | 1.1 (1.6) | 0.10 [−0.20, 0.41] | −0.003 | .517 | .689 |
| | Female | Glutamate | 2.3 (3.1) | 0.22 [−0.38, 0.83] | −0.008 | .462 | .810 |
| | | Interneurons | 0.7 (2.8) | 0.07 [−0.48, 0.62] | −0.018 | .810 | .810 |

| **Cohort** | **Group** | **Pathway** | **B (SE)** | **β [95% CI]** | $\Delta R^2$ | $p$ | $p_{FDR}$ |
|---|---|---|---|---|---|---|---|
| | | Myelin | 1.3 (2.8) | 0.13 [−0.42, 0.67] | −0.013 | .649 | .810 |
| | | Neuroinflammation | 1.6 (3.7) | 0.15 [−0.56, 0.86] | −0.015 | .675 | .810 |
| | | Oxidative stress | −2.1 (2.6) | −0.20 [−0.71, 0.30] | −0.006 | .421 | .810 |
| | Male | Glutamate | 1.5 (2.4) | 0.14 [−0.30, 0.58] | −0.005 | .528 | .795 |
| | | Interneurons | −1.0 (2.2) | −0.10 [−0.50, 0.31] | −0.006 | .636 | .795 |
| | | Myelin | −0.6 (2.5) | −0.05 [−0.52, 0.41] | −0.008 | .821 | .821 |
| | | Neuroinflammation | 1.5 (2.0) | 0.14 [−0.22, 0.50] | −0.003 | .448 | .795 |
| | | Oxidative stress | 4.3 (2.5) | 0.41 [−0.07, 0.88] | 0.015 | .092 | .462 |
| PAFIP | Full sample | Glutamate | 0.7 (2.9) | 0.04 [−0.32, 0.41] | −0.007 | .810 | .973 |
| | | Interneurons | 2.2 (2.9) | 0.14 [−0.22, 0.50] | −0.003 | .440 | .733 |
| | | Myelin | −2.6 (2.8) | −0.16 [−0.51, 0.18] | −0.001 | .354 | .733 |
| | | Neuroinflammation | 2.4 (2.9) | 0.15 [−0.21, 0.52] | −0.002 | .400 | .733 |
| | | Oxidative stress | −0.1 (2.8) | −0.01 [−0.36, 0.35] | −0.008 | .973 | .973 |
| | Female | Glutamate | 1.1 (3.7) | 0.07 [−0.42, 0.57] | −0.018 | .767 | .767 |
| | | Interneurons | 1.4 (4.4) | 0.09 [−0.48, 0.67] | −0.018 | .754 | .767 |
| | | Myelin | −4.7 (3.9) | −0.31 [−0.83, 0.20] | 0.009 | .230 | .767 |
| | | Neuroinflammation | 3.2 (4.4) | 0.21 [−0.37, 0.80] | −0.009 | .470 | .767 |
| | | Oxidative stress | −3.2 (4.1) | −0.21 [−0.76, 0.34] | −0.008 | .443 | .767 |
| | Male | Glutamate | −5.1 (5.6) | −0.32 [−1.01, 0.38] | −0.003 | .367 | .917 |
| | | Interneurons | 2.2 (4.3) | 0.14 [−0.40, 0.68] | −0.011 | .606 | .917 |
| | | Myelin | −2.0 (4.0) | −0.13 [−0.63, 0.37] | −0.011 | .613 | .917 |
| | | Neuroinflammation | 1.1 (4.1) | 0.07 [−0.45, 0.58] | −0.014 | .794 | .917 |
| | | Oxidative stress | 0.4 (3.9) | 0.03 [−0.47, 0.52] | −0.014 | .917 | .917 |
| **GDS** | | | | | | | |
| TIPP | Full sample | Glutamate | −0.12 (0.16) | −0.22 [−0.81, 0.37] | −0.009 | .451 | .962 |
| | | Interneurons | 0.02 (0.16) | 0.04 [−0.54, 0.63] | −0.021 | .881 | .962 |
| | | Myelin | 0.03 (0.20) | 0.05 [−0.69, 0.79] | −0.021 | .893 | .962 |
| | | Neuroinflammation | −0.01 (0.12) | −0.01 [−0.47, 0.44] | −0.022 | .948 | .962 |
| | | Oxidative stress | −0.01 (0.17) | −0.01 [−0.62, 0.59] | −0.021 | .962 | .962 |
| | Female | Glutamate | −0.52 (0.23) | −1.14 [−2.73, 0.45] | 0.170 | .107 | .178 |
| | | Interneurons | −0.41 (0.13) | −0.90 [−1.80, 0.01] | 0.185 | .051 | .127 |
| | | Myelin | 0.55 (0.61) | 1.22 [−3.07, 5.50] | −0.016 | .433 | .433 |
| | | Neuroinflammation | −0.28 (0.09) | −0.61 [−1.21, −0.01] | 0.078 | .048 | .127 |
| | | Oxidative stress | −0.22 (0.17) | −0.49 [−1.72, 0.75] | 0.020 | .297 | .371 |
| | Male | Glutamate | −0.27 (0.24) | −0.47 [−1.31, 0.38] | 0.008 | .270 | .786 |
| | | Interneurons | −0.14 (0.22) | −0.25 [−1.02, 0.52] | −0.018 | .512 | .786 |
| | | Myelin | −0.06 (0.23) | −0.11 [−0.92, 0.71] | −0.030 | .786 | .786 |
| | | Neuroinflammation | −0.06 (0.14) | −0.10 [−0.62, 0.41] | −0.027 | .691 | .786 |
| | | Oxidative stress | −0.13 (0.29) | −0.23 [−1.28, 0.82] | −0.024 | .653 | .786 |
| PAFIP | Full sample | Glutamate | 0.10 (0.13) | 0.14 [−0.21, 0.49] | −0.003 | .437 | .706 |
| | | Interneurons | 0.07 (0.13) | 0.10 [−0.25, 0.45] | −0.005 | .565 | .706 |
| | | Myelin | 0.22 (0.12) | 0.30 [−0.03, 0.63] | 0.016 | .076 | .381 |
| | | Neuroinflammation | 0.11 (0.13) | 0.15 [−0.20, 0.50] | −0.002 | .399 | .706 |
| | | Oxidative stress | 0.03 (0.13) | 0.04 [−0.30, 0.39] | −0.007 | .794 | .794 |
| | Female | Glutamate | 0.13 (0.13) | 0.22 [−0.21, 0.65] | 0.000 | .318 | .749 |
| | | Interneurons | 0.11 (0.15) | 0.17 [−0.33, 0.68] | −0.008 | .492 | .749 |
| | | Myelin | 0.18 (0.14) | 0.30 [−0.16, 0.76] | 0.010 | .199 | .749 |

| Cohort | Group | Pathway | B (SE) | β [95% CI] | $\Delta R^2$ | $p$ | $p_{FDR}$ |
|---|---|---|---|---|---|---|---|
| | | Neuroinflammation | 0.08 (0.16) | 0.14 [−0.38, 0.65] | −0.011 | .599 | .749 |
| | | Oxidative stress | 0.02 (0.15) | 0.03 [−0.45, 0.51] | −0.015 | .899 | .899 |
| | Male | Glutamate | 0.44 (0.28) | 0.54 [−0.14, 1.23] | 0.021 | .120 | .435 |
| | | Interneurons | 0.23 (0.21) | 0.28 [−0.24, 0.80] | 0.002 | .287 | .435 |
| | | Myelin | 0.21 (0.19) | 0.26 [−0.21, 0.74] | 0.003 | .275 | .435 |
| | | Neuroinflammation | 0.19 (0.20) | 0.23 [−0.26, 0.73] | −0.001 | .348 | .435 |
| | | Oxidative stress | 0.12 (0.20) | 0.14 [−0.34, 0.63] | −0.009 | .560 | .560 |

Note: β (SE), standardized coefficient and standard error from models. $p$, uncorrected $p$ value; $p_{FDR}$, Benjamini–Hochberg adjusted $p$ value across the five pathways within each outcome, cohort and group (bold, $p_{FDR} < .05$). Abuse (any – presence of either sexual, physical or emotional) is a single test per model. Full-sample models were adjusted for age, SES, sex and PC1–PC5; sex-stratified models for age, SES and PC1–PC5.

#### **Supplementary Table 7.** Decomposition of the neuroinflammation $PRS_{eQTL}$ × childhood abuse interaction on global functioning (GAF)

**A. PRS slopes by abuse status and interaction (standardized coefficients)**

| | | PRS slope, no abuse | | | PRS slope, abused | | | PRS × abuse (difference in slopes) | | |
|---|---|---|---|---|---|---|---|---|---|---|
| **Cohort** | **Group** | **β [95% CI]** | $p$ | $p_{FDR}$ | **β [95% CI]** | $p$ | $p_{FDR}$ | **β [95% CI]** | $p$ | $p_{FDR}$ |
| TIPP | Full sample | 0.10 [−0.08, 0.25] | .291 | .455 | −0.35 [−0.62, −0.09] | .010 | **.027** | −0.44 [−0.76, −0.13] | .009 | **.019** |
| | Female | 0.39 [0.05, 0.73] | .025 | .126 | −0.47 [−0.95, 0.01] | .055 | .188 | −0.86 [−1.45, −0.27] | .005 | **.025** |
| | Male | 0.01 [−0.20, 0.19] | .955 | .955 | −0.32 [−0.65, 0.01] | .057 | .224 | −0.32 [−0.70, 0.07] | .106 | .189 |
| PAFIP | Full sample | 0.14 [−0.08, 0.35] | .206 | .344 | −0.26 [−0.55, 0.02] | .071 | .130 | −0.40 [−0.75, −0.04] | .029 | .071 |
| | Female | 0.09 [−0.27, 0.46] | .604 | .754 | −0.66 [−1.04, −0.29] | .001 | **.004** | −0.76 [−1.27, −0.25] | .004 | **.022** |
| | Male | 0.11 [−0.16, 0.38] | .420 | .525 | 0.15 [−0.30, 0.59] | .516 | .773 | 0.03 [−0.50, 0.57] | .896 | .896 |

**B. Effect of abuse on GAF at low, average and high $PRS_{eQTL}$**

| | | PRS = −1 SD | | | PRS = 0 (average) | | | PRS = +1 SD | | |
|---|---|---|---|---|---|---|---|---|---|---|
| **Cohort** | **Group** | **GAF pts** | **β [95% CI]** | $p$ | **GAF pts** | **β [95% CI]** | **p** | **GAF pts** | **β [95% CI]** | **p** |
| TIPP | Full sample | 7.5 | 0.45 [−0.02, 0.92] | .062 | 7.5 | −0.01 [−0.31, 0.32] | .974 | -7.3 | −0.44 [−0.85, −0.02] | **.040** |
| | Female | 27.2 | 1.38 [0.50, 2.26] | **.003** | 10.2 | 0.52 [0.00, 1.04] | **.049** | −6.7 | −0.34 [−1.03, 0.35] | .326 |
| | Male | 1.6 | 0.11 [−0.48, 0.69] | .721 | 3.2 | −0.21 [−0.63, 0.21] | .321 | −7.9 | −0.52 [−1.07, 0.02] | .060 |
| PAFIP | Full sample | 7.3 | 0.25 [−0.26, 0.76] | .330 | −4.3 | −0.15 [−0.51, 0.21] | .420 | −15.8 | −0.55 [−1.05, −0.04] | **.034** |
| | Female | 19.8 | 0.68 [−0.06, 1.43] | .070 | −2.2 | −0.07 [−0.58, 0.43] | .768 | −24.1 | −0.83 [−1.53, −0.14] | **.019** |
| | Male | −6.1 | −0.21 [−0.95, 0.52] | .562 | −5.1 | −0.18 [−0.71, 0.35] | .497 | −4.1 | −0.15 [−0.90, 0.61] | .703 |

Note: For each pathway, cohort and group, the table shows the PRS slope in non-abused and abused patients, the effect of abuse at average PRS, and the PRS × abuse interaction (difference in slopes). Coefficients are standardized (GAF in SD units, PRS per SD). $p_{FDR}$ is corrected across the five pathways within each cohort, group and term.

### Three-way interaction

**Supplementary Table 8.** Three-way interaction (PRS × childhood abuse × sex) on (A) global functioning, (B) symptom severity and (C) global cognitive deficit, full sample.

| Cohort | Pathway | β (SE) | 95% CI | $p$ | $p_{FDR}$ |
| --- | --- | --- | --- | --- | --- |
| A.GAF | | | | | |
| TIPP | Neuroinflammation | −0.55 (0.36) | [−1.26, 0.16] | .130 | .615 |
| | Interneurons | −0.16 (0.32) | [−0.80, 0.48] | .669 | .615 |
| | Glutamate | −0.28 (0.36) | [−0.99, 0.42] | .428 | .615 |
| | Oxidative stress | 0.37 (0.34) | [−0.30, 1.03] | .280 | .615 |
| | Myelin | −0.18 (0.36) | [−0.90, 0.53] | .612 | .615 |
| PAFIP | Neuroinflammation | −0.58 (0.37) | [−1.31, 0.15] | .116 | .299 |
| | Interneurons | −0.45 (0.37) | [−1.17, 0.27] | .221 | .369 |
| | Glutamate | −0.08 (0.42) | [−0.91, 0.75] | .846 | .846 |
| | Oxidative stress | 0.16 (0.35) | [−0.54, 0.86] | .658 | .822 |
| | Myelin | 0.55 (0.35) | [−0.14, 1.23] | .120 | .299 |
| B. BPRS | | | | | |
| TIPP | Neuroinflammation | −0.09 (0.38) | [−0.84, 0.66] | .815 | .985 |
| | Interneurons | 0.16 (0.33) | [−0.50, 0.81] | .638 | .985 |
| | Glutamate | 0.01 (0.36) | [−0.71, 0.72] | .985 | .985 |
| | Oxidative stress | −0.61 (0.34) | [−1.27, 0.05] | .070 | .352 |
| | Myelin | 0.27 (0.35) | [−0.43, 0.97] | .445 | .985 |
| PAFIP | Neuroinflammation | 0.15 (0.38) | [−0.61, 0.90] | .701 | .861 |
| | Interneurons | −0.08 (0.38) | [−0.83, 0.67] | .829 | .861 |
| | Glutamate | 0.19 (0.42) | [−0.65, 1.02] | .660 | .861 |
| | Oxidative stress | −0.32 (0.36) | [−1.04, 0.39] | .370 | .861 |
| | Myelin | −0.06 (0.35) | [−0.76, 0.64] | .861 | .861 |
| C. GDS | | | | | |
| TIPP | Neuroinflammation | 0.59 (0.79) | [−1.01, 2.20] | .459 | .764 |
| | Interneurons | 0.79 (0.69) | [−0.61, 2.19] | .260 | .764 |
| | Glutamate | −0.18 (0.81) | [−1.83, 1.46] | .822 | .898 |
| | Oxidative stress | 0.70 (0.76) | [−0.83, 2.23] | .361 | .764 |
| | Myelin | −0.21 (1.60) | [−3.45, 3.03] | .898 | .898 |
| PAFIP | Neuroinflammation | −0.29 (0.36) | [−1.01, 0.42] | .419 | .566 |
| | Interneurons | −0.36 (0.36) | [−1.08, 0.36] | .321 | .566 |
| | Glutamate | −0.36 (0.41) | [−1.16, 0.45] | .380 | .566 |
| | Oxidative stress | −0.26 (0.35) | [−0.95, 0.43] | .453 | .566 |
| | Myelin | 0.05 (0.33) | [−0.61, 0.71] | .885 | .885 |

β (SE), standardized coefficient of the PRS × abuse × sex term (outcome, age and SES z-scored; PRS z-scored within cohort; sex coded 0 = male, 1 = female) and its standard error. A negative value indicates a more negative PRS × abuse interaction in female than in male patients. CI, 95% confidence interval; p, uncorrected p value; pFDR, Benjamini–Hochberg adjusted p value across the five pathways within each outcome and cohort. Models included all lower-order terms and were adjusted for age, SES and PC1–PC5. The test has limited power; a non-significant result does not show absence of a sex difference. GDS: TIPP n = 53.

### Meta-analysis results

**Supplementary Table 9**. Inverse-variance-weighted meta-analysis of pooled G × E coefficients of TIPP and PAFIP on GAF

| Pathway | Group | β (SE) | 95% CI | $p$ | $p_{FDR}$ |
|---|---|---|---|---|---|
| Neuroinflammation | Full sample | −0.42 (0.12) | [−0.66, −0.20] | <.001 | **<.001** |
| | Female | −0.80 (0.19) | [−1.18, −0.42] | <.001 | **<.001** |
| | Male | −0.19 (0.16) | [−0.51, 0.10] | .127 | .357 |
| Interneurons | Full sample | −0.42 (0.12) | [−0.67, −0.21] | <.001 | **<.001** |
| | Female | −0.56 (0.18) | [−0.91, −0.21] | .002 | **.005** |
| | Male | −0.26 (0.17) | [−0.59, 0.07] | .092 | .318 |
| Glutamate | Full sample | −0.32 (0.13) | [−0.57, −0.07] | .011 | **.018** |
| | Female | −0.39 (0.18) | [−0.74, −0.04] | .030 | .050 |
| | Male | −0.29 (0.197) | [−0.67, 0.10] | .147 | .357 |
| Oxidative stress | Full sample | −0.09 (0.12) | [−0.32, 0.14] | .450 | .562 |
| | Female | −0.05 (0.17) | [−0.38, 0.28] | .768 | .768 |
| | Male | −0.18 (0.18) | [−0.53, 0.17] | .317 | .357 |
| Myelin | Full sample | 0.00 (0.12) | [−0.24, 0.24] | .986 | .986 |
| | Female | 0.22 (0.18) | [−0.14, 0.57] | .234 | .292 |
| | Male | −0.16 (0.18) | [−0.51, 0-19] | .357 | .357 |

Note: Cohort estimates were pooled by inverse-variance-weighted fixed-effects meta-analysis. β, pooled standardized interaction coefficient; SE, standard error; CI, confidence interval; $p_{FDR}$, Benjamini-Hochberg adjusted $p$ value across the five pathways within each group (bold, $p_{FDR} < .05$). Full-sample cohort models were adjusted for age, SES, sex and PC1–PC5; sex-stratified models for age, SES and PC1–PC5.

### G × E results with PRSice-2

**Supplementary Table 10.** G × E on GAF results with cross-validation method PRSice-2

| Cohort | Group | Pathway | B (SE) | β [95% CI] | $\Delta R^2$ | $p$ | $p_{FDR}$ |
|---|---|---|---|---|---|---|---|
| TIPP | Full sample | Glutamate | −2.3 (2.7) | −0.14 [−0.45, 0.18] | −0.001 | .397 | .397 |
| | | Interneurons | −3.5 (2.6) | −0.21 [−0.52, 0.10] | 0.004 | .187 | .293 |
| | | Myelin | −3.2 (2.7) | −0.19 [−0.51, 0.13] | 0.002 | .235 | .293 |
| | | Neuroinflammation | −6.1 (2.6) | −0.37 [−0.68, −0.06] | 0.023 | .021 | .106 |
| | | Oxidative stress | 3.7 (2.6) | 0.22 [−0.08, 0.53] | 0.006 | .153 | .293 |
| | Female | Glutamate | −4.9 (4.9) | −0.25 [−0.74, 0.25] | 0.000 | .322 | .602 |
| | | Interneurons | −0.7 (4.6) | −0.04 [−0.51, 0.43] | −0.016 | .873 | .873 |
| | | Myelin | 2.1 (6.3) | 0.11 [−0.54, 0.75] | −0.014 | .740 | .873 |
| | | Neuroinflammation | −19.5 (5.1) | −0.99 [−1.51, −0.48] | 0.179 | <.001 | **.001** |
| | | Oxidative stress | 4.7 (5.1) | 0.24 [−0.28, 0.75] | −0.002 | .361 | .602 |
| | Male | Glutamate | −0.3 (3.3) | −0.02 [−0.46, 0.41] | −0.009 | .917 | .917 |
| | | Interneurons | −4.9 (3.5) | −0.33 [−0.79, 0.13] | 0.009 | .157 | .392 |
| | | Myelin | −5.4 (2.9) | −0.37 [−0.75, 0.02] | 0.021 | .062 | .311 |
| | | Neuroinflammation | −3.2 (3.1) | −0.21 [−0.62, 0.19] | 0.001 | .303 | .505 |
| | | Oxidative stress | 0.5 (3.3) | 0.03 [−0.40, 0.47] | −0.008 | .887 | .917 |
| PAFIP | Full sample | Glutamate | 2.4 (5.2) | 0.08 [−0.27, 0.44] | −0.006 | .643 | .696 |
| | | Interneurons | −6.4 (5.1) | −0.22 [−0.57, 0.12] | 0.005 | .207 | .516 |
| | | Myelin | 2.1 (5.4) | 0.07 [−0.30, 0.44] | −0.007 | .696 | .696 |
| | | Neuroinflammation | −8.6 (5.1) | −0.30 [−0.65, 0.05] | 0.014 | .096 | .481 |
| | | Oxidative stress | −3.8 (5.1) | −0.13 [−0.48, 0.22] | −0.004 | .461 | .696 |
| | Female | Glutamate | 0.5 (8.1) | 0.02 [−0.55, 0.58] | −0.019 | .950 | .957 |
| | | Interneurons | −10.4 (6.8) | −0.36 [−0.83, 0.11] | 0.023 | .132 | .317 |
| | | Myelin | 9.9 (7.5) | 0.34 [−0.18, 0.86] | 0.014 | .190 | .317 |
| | | Neuroinflammation | −19.8 (8.2) | −0.69 [−1.26, −0.11] | 0.077 | .020 | .099 |
| | | Oxidative stress | 0.4 (7.6) | 0.01 [−0.51, 0.54] | −0.017 | .957 | .957 |
| | Male | Glutamate | 3.2 (7.3) | 0.11 [−0.40, 0.62] | −0.013 | .661 | .929 |
| | | Interneurons | −0.7 (7.4) | −0.03 [−0.55, 0.50] | −0.016 | .921 | .929 |
| | | Myelin | −14.8 (8.1) | −0.52 [−1.09, 0.05] | 0.035 | .075 | .373 |
| | | Neuroinflammation | 0.6 (6.8) | 0.02 [−0.46, 0.50] | −0.016 | .929 | .929 |
| | | Oxidative stress | −4.1 (6.9) | −0.14 [−0.63, 0.34] | −0.010 | .552 | .929 |

Note: B (SE), unstandardized interaction coefficient and standard error (GAF points); β [95% CI], standardized coefficient (GAF, age and SES; z-scored PRS within cohort) and 95% confidence interval; $\Delta R^2$, change in adjusted $R^2$ when the interaction term is added; $p$, uncorrected p value; $p_{FDR}$, Benjamini-Hochberg adjusted $p$ value across the five pathways within each cohort and group (bold, $p_{FDR}<.05$). Full-sample models were adjusted for age, SES, sex and PC1–PC5; sex-stratified models for age, SES and PC1–PC5. BPRS and GDS results with PRSice-2 are not shown in the supplementary material.

**Supplementary Figure 6**. G × E interaction on GAF with PRSice-2

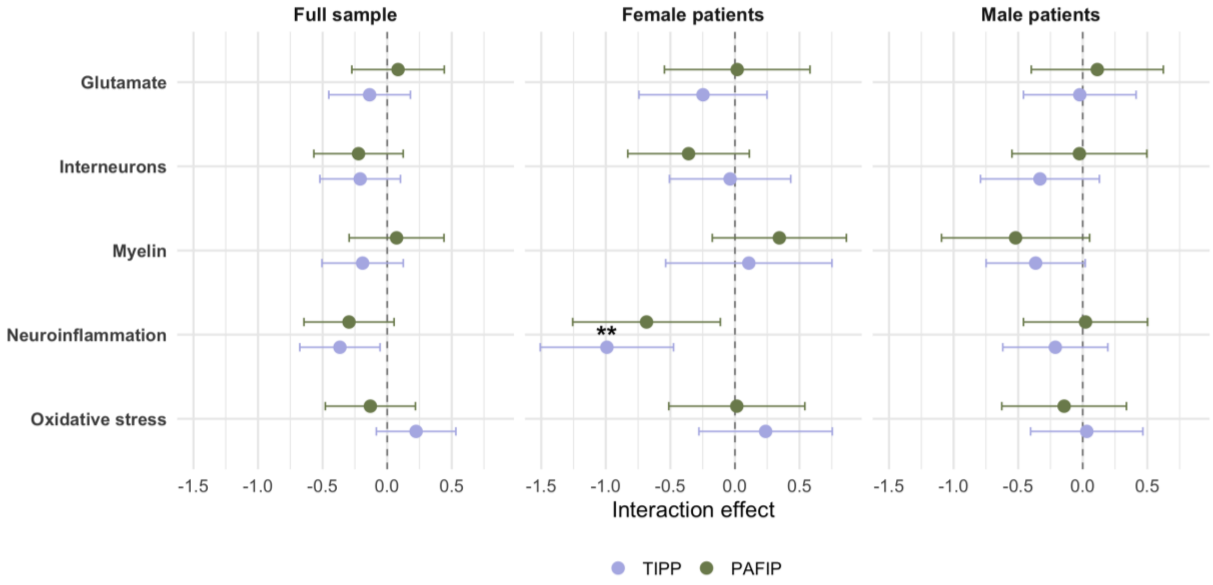


### Exploratory analyses (abuse subtypes and the role of neglect)

**Supplementary Table 11.** Exploratory PRS × abuse-subtype interactions on global functioning (GAF, worst), by cohort, group and pathway.

| | | | Sexual abuse | | | Physical abuse | | | Emotional abuse | | |
|---|---|---|---|---|---|---|---|---|---|---|---|
| **Cohort** | **Group** | **Pathway** | **β (SE)** | $p$ | $p_{FDR}$ | **β (SE)** | $p$ | $p_{FDR}$ | **β (SE)** | $p$ | $p_{FDR}$ |
| TIPP | Full sample | Neuroinflammation | −0.78 (0.25) | .002 | **.015** | −0.47 (0.16) | .004 | **.020** | 0.31 (0.29) | .289 | .482 |
| | | Interneurons | −0.49 (0.22) | .028 | .083 | −0.51 (0.16) | .002 | **.015** | −0.30 (0.32) | .340 | .509 |
| | | Glutamate | −0.36 (0.25) | .157 | .295 | −0.51 (0.18) | .005 | **.020** | −0.40 (0.56) | .476 | .533 |
| | | Oxidative stress | −0.18 (0.22) | .418 | .533 | −0.13 (0.17) | .430 | .533 | 0.45 (0.29) | .127 | .273 |
| | | Myelin | −0.41 (0.22) | .067 | .168 | −0.13 (0.19) | .497 | .533 | 0.03 (0.28) | .916 | .916 |
| | Female | Neuroinflammation | −1.26 (0.34) | <.001 | **.007** | −0.88 (0.31) | .006 | **.040** | | | |
| | | Interneurons | −0.66 (0.26) | .013 | **.040** | −0.67 (0.25) | .010 | **.040** | | | |
| | | Glutamate | −0.70 (0.29) | .020 | **.042** | −0.72 (0.28) | .011 | **.040** | | | |
| | | Oxidative stress | −0.35 (0.25) | .167 | .279 | −0.11 (0.24) | .631 | .675 | | | |
| | | Myelin | −0.76 (0.31) | .019 | **.042** | −0.13 (0.30) | .675 | .675 | | | |
| | Male | Neuroinflammation | −0.47 (0.35) | .184 | .459 | −0.34 (0.20) | .087 | .358 | −0.02 (0.38) | .962 | .962 |
| | | Interneurons | 0.37 (0.64) | .563 | .845 | −0.35 (0.23) | .130 | .389 | −0.37 (0.34) | .275 | .590 |
| | | Glutamate | 0.97 (0.57) | .090 | .358 | −0.48 (0.25) | .059 | .358 | −0.28 (0.62) | .655 | .893 |
| | | Oxidative stress | −0.20 (0.59) | .735 | .919 | −0.47 (0.28) | .095 | .358 | −0.04 (0.39) | .921 | .962 |
| | | Myelin | −0.04 (0.32) | .904 | .962 | −0.19 (0.28) | .497 | .828 | −0.29 (0.33) | .388 | .727 |
| PAFIP | Full sample | Neuroinflammation | −0.46 (0.29) | .120 | .389 | −0.46 (0.22) | .036 | .389 | −0.35 (0.22) | .119 | .389 |
| | | Interneurons | −0.25 (0.24) | .305 | .654 | −0.26 (0.18) | .156 | .389 | −0.34 (0.24) | .156 | .389 |
| | | Glutamate | −0.01 (0.26) | .958 | .958 | −0.14 (0.20) | .485 | .891 | −0.06 (0.26) | .832 | .891 |
| | | Oxidative stress | −0.14 (0.23) | .562 | .891 | −0.28 (0.19) | .149 | .389 | −0.07 (0.25) | .791 | .891 |
| | | Myelin | 0.14 (0.27) | .622 | .891 | −0.07 (0.19) | .701 | .891 | 0.07 (0.21) | .747 | .891 |

| | | | **Sexual abuse** | | | **Physical abuse** | | | **Emotional abuse** | | |
|---|---|---|---|---|---|---|---|---|---|---|---|
| **Cohort** | **Group** | **Pathway** | **β (SE)** | $p$ | $p_{FDR}$ | **β (SE)** | $p$ | $p_{FDR}$ | **β (SE)** | $p$ | $p_{FDR}$ |
| | Female | Neuroinflammation | −0.36 (0.33) | .289 | .520 | −0.51 (0.29) | .085 | .427 | −0.83 (0.38) | .031 | .332 |
| | | Interneurons | −0.31 (0.30) | .301 | .520 | −0.26 (0.25) | .307 | .520 | −0.70 (0.34) | .044 | .332 |
| | | Glutamate | 0.00 (0.30) | .996 | .996 | −0.09 (0.24) | .723 | .862 | −0.31 (0.37) | .407 | .555 |
| | | Oxidative stress | 0.07 (0.26) | .805 | .862 | −0.07 (0.25) | .780 | .862 | −0.80 (0.50) | .118 | .441 |
| | | Myelin | 0.30 (0.32) | .347 | .520 | 0.35 (0.28) | .215 | .520 | 0.27 (0.28) | .338 | .520 |
| | Male | Neuroinflammation | | | | −0.27 (0.37) | .465 | .666 | −0.02 (0.30) | .950 | .950 |
| | | Interneurons | | | | 0.09 (0.33) | .795 | .917 | −0.19 (0.35) | .580 | .725 |
| | | Glutamate | | | | −0.09 (0.53) | .860 | .922 | 0.29 (0.41) | .488 | .666 |
| | | Oxidative stress | | | | −0.54 (0.30) | .080 | .660 | 0.27 (0.31) | .388 | .660 |
| | | Myelin | | | | −0.32 (0.26) | .230 | .660 | −0.33 (0.38) | .381 | .660 |

Note: β (SE), standardized interaction coefficient (PRS × abuse subtype) and standard error (GAF, age and SES; PRS); $p$, uncorrected $p$ value; $p_{FDR}$, Benjamini–Hochberg adjusted $p$ value across 15 tests (three abuse subtypes × five pathways) within each cohort and group (bold, $p_{FDR} < .05$). Subtypes were tested in separate models, each against the same covariates as the main analysis (age, SES, PC1–PC5; full-sample models also sex). Blank cells: estimates not shown because very few patients were exposed.

**Supplementary Table 12.** Abuse and neglect in TIPP: overlap (A) and PRS × exposure interactions on global functioning (GAF) for the neuroinflammation PRS (B).

**A. Overlap of abuse and neglect**

| | **Full sample (n = 194)** | **Female (n = 70)** | **Male (n = 124)** |
|---|---|---|---|
| Neither | 118 | 33 | 85 |
| Abuse only | 39 | 20 | 19 |
| Neglect only | 15 | 8 | 7 |
| Both abuse and neglect | 22 | 9 | 13 |

Full sample: phi = 0.29; odds ratio = 4.4 (95% CI 1.96–10.1); Fisher’s exact p = .0001.

**B. Interaction (β) of the neuroinflammation PRS with each exposure**

| | **Full sample (n = 190)** | | **Female (n = 70)** | | **Male (n = 120)** | |
|---|---|---|---|---|---|---|
| **Model (term of interest)** | **β [95% CI]** | **pFDR** | **β [95% CI]** | **pFDR** | **β [95% CI]** | **pFDR** |
| Abuse only | −0.45 [−0.76, −0.13] | .015 | −0.85 [−1.44, −0.26] | .023 | −0.34 [−0.73, 0.04] | .195 |
| Abuse, adjusted for neglect | −0.62 [−0.96, −0.27] | .002 | −0.88 [−1.46, −0.29] | .020 | −0.32 [−0.79, 0.15] | .458 |
| Neglect, adjusted for abuse | 0.45 [0.08, 0.82] | .086 | 0.68 [0.08, 1.28] | .074 | −0.05 [−0.57, 0.48] | .863 |
| Abuse and/or neglect | −0.28 [−0.58, 0.02] | .169 | −0.35 [−0.97, 0.26] | .630 | −0.39 [−0.76, −0.03] | .065 |

Note: Neglect was available in TIPP only. Panel A: number of patients with complete data; sex counts add to the full sample (n = 194). Panel B: standardized PRS × exposure interaction coefficient (outcome, age and SES z-scored; PRS z-scored within cohort) with 95% CI; pFDR, Benjamini–Hochberg adjusted p value across the five pathways within each model and group. All models were fitted on the same complete cases (n = 190, 70, 120) and adjusted for age, SES and PC1–PC5 (full sample also for sex). “Abuse only”: PRS × abuse; “Abuse, adjusted for neglect”: PRS × abuse in a model that also contains PRS × neglect; “Neglect, adjusted for abuse”: the PRS × neglect term from that model; “Abuse and/or neglect”: PRS × a combined exposure (either or both). Interneurons and glutamate showed the same direction in the full sample; exploratory analysis with small subgroups.
